# Longitudinal transcriptomic and neuropsychological profiling in acquired brain injury during music-based intervention: the EUTERPE_adn project

**DOI:** 10.64898/2026.12.29.26371541

**Authors:** Sandra Viz-Lasheras, Alberto Gómez-Carballa, Nour El Zahraa Mallah, Laura Navarro, Claudia Rodrigues, Carla Martins, Eugénia Ribeiro, César F. Lima, M. Almudena Gómez Pulido, Federico Martinón-Torres, Adriana Sampaio, Antonio Salas

## Abstract

Music-based interventions are increasingly used in rehabilitation, but their molecular correlates remain largely unexplored. This study investigated longitudinal transcriptomic changes associated with a music-based intervention in individuals with acquired brain injury (ABI). Participants were allocated to a music intervention group (MIG) or a non-intervention group. The intervention comprised 60 hours of music listening, singing, and instrumental performance over nine months. Saliva was collected at four time points (TP1–TP4), and gene expression was analyzed using the NanoString *n*Counter Host Response Panel. Executive functions, verbal fluency, and psychological outcomes were also assessed. Compared with the non-MIG, the MIG showed more transcripts changing across pairwise comparisons and more PCA dispersion. *CCL20* showed opposite longitudinal expression patterns between groups, increasing in the MIG and decreasing in the non-MIG. *IFNAR1* was the only gene showing a significant expression change in the MIG in the TP1–TP4 comparison. Weighted gene co-expression network analysis identified two modules associated with the temporal expression pattern in the MIG, with *ACSL1* and *RAB7A* as hub genes. These modules were enriched in neutrophil degranulation and macroautophagy pathways, respectively. The latter enrichment involved eight genes spanning the autophagy-lysosomal system, all showing higher expression at TP4 than at baseline. No autophagy-related pathways were detected in the non-MIG. Cognitive trajectories did not differ between groups after correction for multiple comparisons, and questionnaire scores in the MIG did not change significantly. Semantic fluency remained stable in the MIG and declined in the non-MIG, although this difference did not survive correction for multiple comparisons. These findings provide evidence of longitudinal transcriptomic changes associated with a music-based intervention in ABI, particularly involving autophagy-lysosomal and innate immune pathways.

## Introduction

Acquired brain injury (ABI), resulting from conditions such as stroke or traumatic brain injury (TBI), can lead to persistent motor, cognitive, communicative, and emotional impairments, often affecting functional independence and quality of life. Although conventional rehabilitation remains essential, complementary approaches capable of engaging multiple domains of brain function have attracted increasing attention. Among these, music-based interventions have emerged as promising, non-invasive strategies that may support recovery through the combined activation of auditory, motor, cognitive, emotional, and social processes [1–3].

Music engages widely distributed neural networks involved in perception, attention, memory, movement, and emotion. Its potential therapeutic value extends beyond passive listening to activities such as singing, rhythmic exercises, and instrumental performance. Systematic reviews and meta-analyses suggest that music-based interventions can improve several rehabilitation outcomes following brain injury, including gait, upper-limb function, communication, cognitive performance, and emotional and social functioning. However, the available evidence remains heterogeneous in terms of intervention protocols, study populations, and outcome measures, highlighting the need for further research [3].

Research on music and health has traditionally focused on behavioral, neuropsychological, and neurophysiological outcomes. More recently, the emergence of sensogenomics has opened an additional avenue by investigating how sensory stimuli, including music, may be associated with changes in gene expression and other molecular processes. This framework applies discovery-based omics approaches to characterize biological responses to sensory stimulation, including changes in transcriptional activity and biological pathways, providing information that cannot be obtained from behavioral assessments alone [4].

Previous studies have provided evidence that musical stimulation is associated with measurable changes in peripheral gene expression. In individuals with age-related cognitive disorders (ACD), music exposure was associated with broader transcriptomic responses than those observed in healthy controls, affecting genes and pathways related to autophagy, vesicle organization, and endosomal function [5]. Subsequent work extended these observations to the buccal transcriptome, showing distinct gene expression responses to music in individuals with ACD and healthy controls, involving neurodegeneration-related and immune pathways [6]. These findings support the feasibility of investigating music-related molecular responses in peripheral tissues and suggest that such responses may vary according to participants’ clinical characteristics.

Saliva represents an attractive biological material for this purpose. Its collection is non-invasive, straightforward, and suitable for repeated sampling, making it particularly useful in longitudinal studies involving individuals with physical or cognitive difficulties. Saliva contains host-derived molecular components from oral epithelial and immune cells, as well as microorganisms and their molecular products, offering opportunities to investigate different aspects of the biological response to external stimuli. Recent work has demonstrated the feasibility of saliva-based RNA sequencing to explore molecular responses to music [7]. In individuals with autism spectrum disorder, an exploratory study identified transcriptional and microbial signals associated with music exposure, including changes in genes and pathways related to immune regulation, cellular metabolism, and epithelial biology [8]. Although these findings cannot be directly extrapolated to ABI, they provide methodological support for using saliva to investigate molecular responses to behavioral and sensory interventions.

Further support for exploring this relationship comes from integrative research comparing music-associated molecular signatures with those reported in TBI. A recent proof-of-concept study identified overlapping transcriptomic and epigenomic signatures involving genes and pathways associated with synaptic plasticity, neuroinflammation, and neuronal function [9]. These findings suggest possible molecular intersections between responses to music and biological processes implicated in brain injury. Nevertheless, such comparisons remain indirect and do not establish that music induces these molecular changes in individuals with ABI. Direct investigation in affected populations is therefore warranted.

The present study investigated longitudinal changes in salivary gene expression associated with a nine-month music-based intervention in individuals with ABI. Neuropsychological and psychological outcomes were also assessed over the intervention period. To the best of current knowledge, this is the first study to investigate long-term transcriptomic responses associated with a music-based intervention in individuals with ABI.

## Methods

### Study design and participants

This study was conducted within the framework of EUTERPE_adn, a research project developed within the broader Sensogenomics initiative (https://www.sensogenomics.com) [4, 10]. Unlike previous studies within the Sensogenomics project [1, 3, 5–9, 11–13], which investigated the effects of short-term musical stimuli on transcriptomic and proteomic profiles in healthy and disease conditions (cognitive disorders, autism spectrum disorder, ABI), the present study represents, to the best of our knowledge, the first longitudinal investigation of the transcriptomic effects of a long-term musical intervention in individuals with ABI. More specifically, it represents the first longitudinal investigation of transcriptomic responses to a nine-month music-based intervention in individuals with ABI.

A randomized controlled design was employed, in which participants with ABI were randomly assigned to one of two groups using a computer-generated random sequence: (*i*) a Music Intervention Group (MIG), which participated in a total of 60 hours of music-based activities over nine months (one academic year), including music listening, singing, and instrumental performance; in addition to the regular activities provided by the Sarela association; and (*ii*) a non-Music Intervention Group (non-MIG), which continued participating in the regular activities provided by the association but did not receive the additional music-based intervention (**Figure 1**). These regular activities were also available to MIG participants on days other than those scheduled for the music-based intervention.

**Figure 1.**
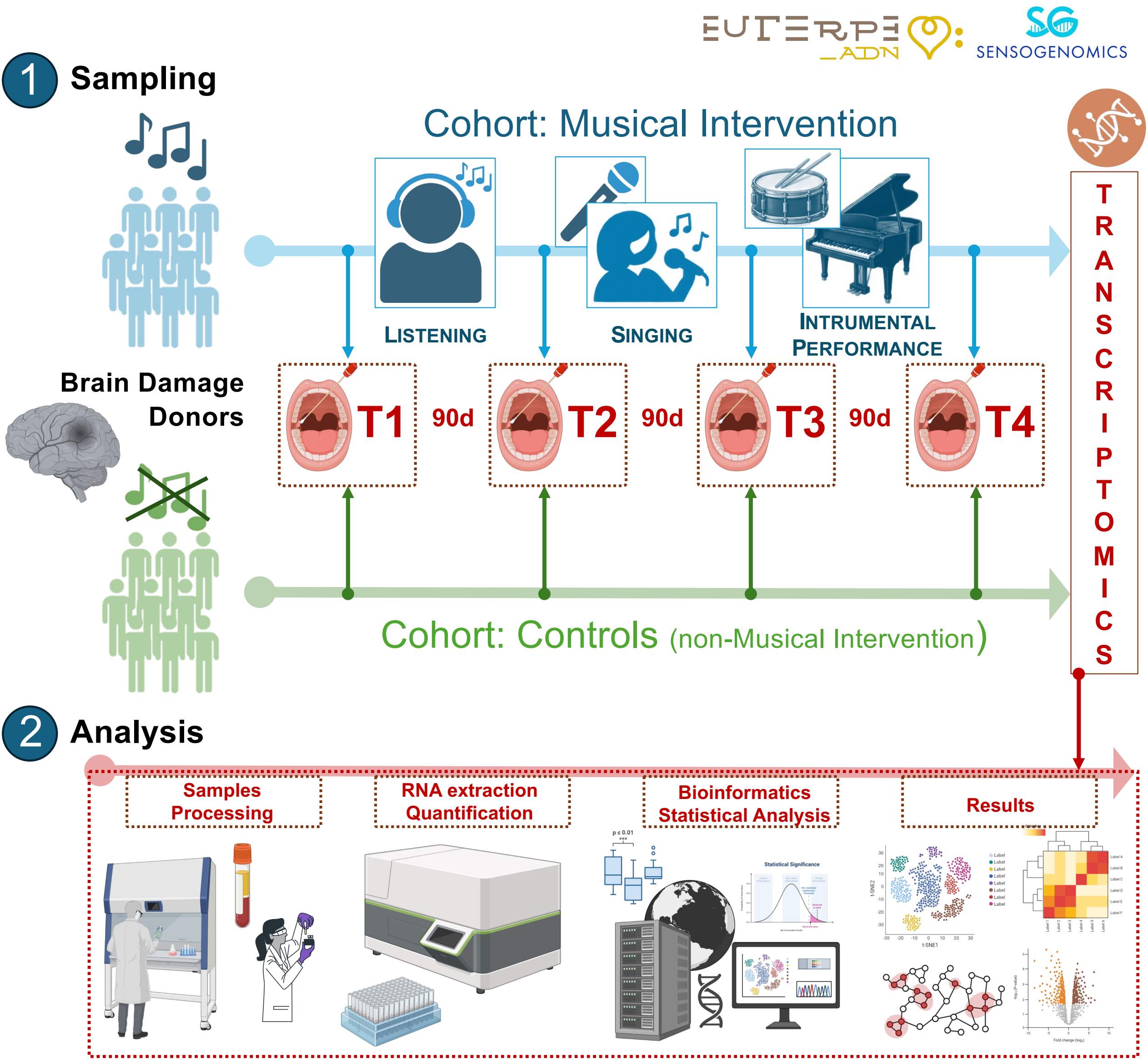
Schematic representation of the experimental design used in the present study.

Saliva samples were collected at four time points (TPs) throughout the longitudinal study. TP1 corresponded to baseline and was collected three months before the musical intervention began. TP2 was collected after the first intervention phase (music listening), TP3 after the second phase (singing), and TP4 after completion of the final intervention phase (instrumental performance) (**Figure 1**). All saliva samples were collected using Oragene RNA devices (ORE-100; DNAgenotek).

The Sarela trial enrolled 45 adults with ABI (25 MIG and 20 non-MIG); transcriptomic data were available for 23 of them: 15 participants who received the musical intervention (aged 29–80 years; mean age 61.2 years, standard deviations [SD] 14.3; 9 males and 6 females) and 8 participants allocated to the control group (aged 43–87 years; mean age 60.1 years, SD: 15.1; 4 males and 4 females) (**Table 1**). All participants were in the chronic phase after injury (median 7.3 and 5.6 years since injury in the MIG and non-MIG), and 21 of the 22 participants with available information on injury etiology had a non-traumatic etiology (**Table 2**). Saliva samples collected at the four TPs were used to assess longitudinal changes in gene expression, both within each group and between the intervention and control groups. Neuropsychological and psychological outcomes were also assessed as part of the trial and are presented in this study.

**Table 1.** Demographic characteristics of the study participants and sample availability across the four time points.

| **Group** | ***n*** | **Sex (male)** | **Age, mean (range), SD** | **TP1 (%)** | **TP2 (%)** | **TP3 (%)** | **TP4 (%)** |
|---|---|---|---|---|---|---|---|
| MIG | 15 | 9 | 61.2 (29–80), 14.3 | 80.0 | 66.7 | 60.0 | 86.7 |
| Non-MIG | 8 | 4 | 60.1 (43–87), (15.1) | 87.5 | 50.0 | 62.5 | 100 |

**Table 2.** Baseline clinical and psychological characteristics of the participants with neuropsychological data.

| **Characteristic** | **MIG (*n*=15)** | **non-MIG (*n*=8)** | **SMD** |
|---|---|---|---|
| Education, years, mean (SD) | 11.4 (2.4) [14] | 9.0 (4.5) | 0.65 |
| Years since injury, median (IQR) | 7.3 (3.9–9.0) [13] | 5.6 (3.6–10.2) | – |
| Non-traumatic etiology, n/N | 14/14 | 7/8 | – |
| Degree of disability, %, median (IQR) | 65 (62–73) [7] | 70 (59–76) [4] | – |
| MMSE, mean (SD) | 24.2 (5.3) [14] | 25.9 (3.2) | −0.38 |
| EURO-D, mean (SD) | 4.1 (2.7) [14] | 4.2 (4.1) | −0.03 |
| GAI, mean (SD) | 9.5 (6.8) [14] | 10.2 (7.9) | −0.10 |
| De Jong Gierveld Loneliness Scale, mean (SD) | 3.9 (3.1) [14] | 3.5 (3.3) | 0.11 |
| LSNS-6, mean (SD) | 15.9 (5.4) [14] | 14.4 (4.8) | 0.29 |
| CASP-12, mean (SD) | 34.9 (7.6) [14] | 34.8 (8.7) | 0.01 |
| Purpose in Life, mean (SD) | 31.4 (7.0) [14] | 34.2 (9.9) | −0.33 |
| Gold-MSI musical training, mean (SD) | 14.9 (6.4) [14] | 11.5 (8.1) | 0.47 |
| Sessions attended (of 60), median (IQR) | 55 (52–58) | – | – |

### EUTERPE_adn project

EUTERPE_adn is a cross-border cooperation project between Galicia (Spain) and the Northern Region of Portugal, funded by the Interreg VI-A Spain-Portugal (POCTEP) Programme 2021-2027. The project explores the potential of music-based interventions as complementary, non-pharmacological approaches to promoting brain health, emotional well-being and quality of life, particularly among older adults and individuals with dementia or ABI.

The consortium comprises eight institutions from Galicia and Northern Portugal: FIDIS (project coordinator; Santiago de Compostela, Galicia, Spain), a biomedical research foundation; the University of Minho, through its Psychology Research Centre (CIPsi; Portugal); Fundação Casa da Música (Porto, Portugal); Músicos ao Vivo, Sociedade Cooperativa Galega (Galicia, Spain); Sarela (Galicia, Spain), an association supporting people with ABI; AGADEA (Galicia, Spain), an association for relatives of people with Alzheimer’s disease and other dementias; Alzheimer Portugal; and Santa Casa da Misericórdia do Porto (Portugal). Their complementary expertise spans biomedical research, neuropsychology, psychophysiology, music education, healthcare, and social care. Through experimental studies conducted in Galicia and Northern Portugal, EUTERPE_adn combines live musical experiences and participatory music activities with multidimensional assessments of participants’ responses. These approaches incorporate neuropsychological and physiological evaluations, as well as molecular analyses, including gene expression, to explore potential biological and functional responses to music.

### Musical intervention

The musical intervention comprised three consecutive programs delivered over nine months, totaling 60 one-hour collective sessions conducted by a professional musician. The three programs were allocated an equal number of sessions (20 sessions each). Each program addressed a different dimension of musical engagement: listening, singing, and playing musical instruments, with an emphasis on active participation and shared music-making. The first programs focused on active listening, using a varied repertoire to encourage autobiographical reminiscence, emotional engagement, and exploration of new sound experiences. The repertoire included traditional and popular music, classical and contemporary compositions, and soundscapes. Listening activities were complemented by movement, group discussion, sensory exploration, and participatory exercises. The second program focused on the voice as a means of participation and self-expression. Song selection was adapted to the cultural context of Galicia and the characteristics of the group. The main repertoire included traditional and folk songs, popular music, world music, lullabies, and songs from oral traditions. Activities included conscious breathing, vocal warm-ups and vocalizations, learning new songs, practicing familiar repertoire, vocal improvisation, and group singing. The complete listening and singing repertoires are available at https://euterpe-adn.com/playlist/. The third program involved instrumental music-making, with activities tailored to participants’ functional abilities and using instruments adapted to the needs of individuals with ABI. Instrumental practice and improvisation were used to create inclusive musical experiences in which each participant could contribute according to their individual abilities. Activities included body percussion, traditional rhythms, instrument-making, instrumental accompaniment of familiar songs, improvisation, and collective music-making. Attendance was recorded at every session.

### Psychological and neuropsychological assessment

Psychological and neuropsychological assessments were carried out by trained neuropsychologists, and questionnaires were administered in interview format through Qualtrics. Caregivers provided sociodemographic and clinical information, together with the participants whenever possible. The interview assessed global cognition (MMSE: Mini-Mental State Examination) [14, 15], depressive symptoms (EURO-D) [16, 17], anxiety (Geriatric Anxiety Inventory) [18, 19], loneliness [20, 21], social network (LSNS-6) [22], quality of life (CASP-12) [23, 24], purpose in life [25, 26] and musical training (Gold-MSI) [27]. Executive functions were assessed with two CANTAB tasks [28], Spatial Working Memory and the Multitasking Test, using the key outcome measures recommended by Cambridge Cognition, and with phonemic and semantic verbal fluency [29–31]. The CANTAB tasks were administered at the four time points (M1–M4, corresponding to TP1–TP4, in approximately the same weeks as saliva collection), verbal fluency at M1, and the questionnaires and MMSE at M1 and M4. At M4, the questionnaires were completed by 9 of the 15 MIG participants and 2 of the 8 non-MIG participants. The instruments and outcome measures are described in the **Supplementary Methods** and **Table S1**.

### *n*Counter gene expression analysis

RNA from saliva was isolated using the RNeasy micro kit (Qiagen) following the protocol previously described by Gómez-Carballa et al. [6].

Gene expression was measured through the nCounter MAX (NanoString Technologies) and the *n*Counter Host Response Panel, which covers 785 genes. Hybridization was performed according to the manufacturer’s standard protocol, using a 12x RNA hybridization reaction with 5 μL of RNA input and an 18-h hybridization period for all samples. Samples from the MIG and the non-MIG were processed in the same experimental runs to minimize potential technical variability and batch effects associated with differences in processing batches.

After filtering out genes expressing below the background (defined as genes whose maximum expression value across samples did not exceed the background level), a total of 455 and 449 genes were detected in the MIG and non-MIG, respectively, out of the 785 genes included in the NanoString panel.

### Statistical analysis

Quality control (QC) of the raw expression data was carried out according to the manufacturer’s recommendations to assess technical performance. Samples that did not pass technical QC or had an insufficient number of detected genes were excluded for downstream analysis.

Genes with counts below the background threshold (defined as the mean plus two SD of the negative control probe count across all samples) were excluded from both normalization and the differential expression analysis.

Data normalization was performed using both *DESeq2* [32] and *RUVSeq* [33] packages as described by Bhattacharya et al. [34]. Reference control genes for normalization were identified by selecting genes with stable expression (*P*>0.1, *BaseMean* >30, and |log_2_ Fold Change (FC)| < 0.2) in a preliminary longitudinal differential expression analysis comparing TP1, TP2, TP3, and TP4 separately in the MIG and non-MIG groups. Genes with expression levels below the background were removed.

Longitudinal differential expression analysis was performed separately in the MIG and non-MIG to identify transcriptomic changes across the intervention period (TP1–TP4). Differential expression was assessed using *DESeq2* and applying a likelihood ratio test (LRT) to evaluate the overall effect of timepoint while accounting for inter-individual variability. Additionally, paired differential expression analyses were conducted between selected time points to investigate temporal changes throughout the intervention: (*i*) TP1 *vs*. TP2, (*ii*) TP1 *vs*. TP3, (*iii*) TP1 *vs.* TP4, (*iv*) TP2 *vs.* TP3, and (*v*) TP3 *vs.* TP4. These comparisons were intended to characterize both changes between consecutive time points and cumulative differences relative to baseline.

A combined longitudinal analysis was performed across the four time points to investigate whether MIG exhibited distinct gene expression trajectories compared with non-MIG. This analysis aimed to identify genes showing differential temporal expression patterns between groups, thereby assessing the potential impact of the music intervention on the molecular response associated with ABI.

Weighted gene co-expression network analysis (WGCNA) was conducted using the R package *WGCNA* [35] to identify groups of genes exhibiting coordinated expression patterns over the intervention period (TP1-TP4). Analyses were performed independently in MIG and non-MIG individuals. Normalized gene expression profiles, previously corrected for inter-individual variability, were used to generate signed weighted co-expression networks. A soft-thresholding power of 16 was selected based on criteria recommended by the *WGCNA* developers. Network topology was subsequently characterized by calculating the Topological Overlap Matrix (TOM), from which a dissimilarity matrix (1-TOM) was derived. Gene modules were identified using a minimum module size of 15 genes, and modules with a dendrogram cut height below 0.2 were merged. Identified modules were initially assigned color-based labels and subsequently characterized according to their most highly connected genes (hub genes). To explore the association between co-expression patterns and musical stimulation, module eigengenes were correlated with the corresponding timepoint information (TP1 and TP4). Additionally, Gene Significance (GS) was calculated to assess the strength of the association between individual gene expression profiles and the experimental trait, while Module Membership (MM) was used to quantify the connectivity of each gene within its respective module. *P*-values from multiple comparisons were adjusted using the Benjamini–Hochberg false discovery rate (FDR). GSVA package [36] was used to calculate pathway-specific enrichment scores using the Z-score method (zscoreParam), based on the expression profiles of the eight genes belonging to the macroautophagy pathway. The resulting scores were used to assess differences between TP1 and TP4.

Finally, the overlap between differentially expressed genes (DEGs) identified in the present study and those reported in previous studies investigating transcriptomic responses to musical stimulation was explored [5, 6].

### Cognitive and psychological outcomes

Cognitive and psychological outcomes were analyzed in R v.4.5.2 [37]. CANTAB and verbal fluency outcomes were analyzed with linear mixed-effects models (*lme4*) [38] including Group, Moment and their interaction, the reference score (M0 for CANTAB, M1 for verbal fluency) and baseline MMSE as covariates, and a random intercept for each participant. Fixed effects were tested with Type III F tests, and *P*-values for the Group × Moment interaction were adjusted across the eight cognitive outcomes with the Benjamini–Hochberg procedure [39]. Because only two non-MIG participants completed the M3 questionnaires, changes in the questionnaires and the MMSE were examined within the MIG, with Moment and baseline MMSE (except in the MMSE model) as fixed effects and a random intercept, and *P*-values were adjusted for seven outcomes. Estimated marginal means were obtained with *emmeans* [40]. Sensitivity analyses excluded assessments carried out more than 30 days from the median date of their moment, removed the MMSE covariate, and used square-root (error counts) or log (latency) transformations. Model assumptions were checked with the performance package [41]. Baseline characteristics were compared between groups with standardized mean differences, and the 23 participants were compared with the other 22 trial participants with Mann–Whitney tests (**Table S2**).

## Results

### Participant characteristics, cognitive and psychological outcomes

The groups did not differ in age, global cognition, depressive and anxiety symptoms, loneliness, social network, quality of life and purpose in life at baseline (see **Tables 1** and **Table 2**). The MIG had more years of education and higher musical training scores. MIG participants attended a median of 55 of the 60 sessions (interquartile range 52–58; range 31–60; see **Table 2**). No Group × Moment interaction was found for any CANTAB measure (all *P*≥0.30; *P*_adj_≥0.81) or for phonemic fluency (*P*=0.54; **Table S3**).

Semantic fluency showed an interaction (F(1,18.1)=4.60, *P*=0.046; *P*_adj_=0.37), with the non-MIG showing a decline between M2 and M3 (estimated marginal means 16.1 and 10.6 words) while the MIG remained stable (12.2 and 12.0 words). In the MIG, depressive symptoms did not change significantly between M0 and M3 (EURO-D estimated marginal means 4.2 and 4.9; *P*=0.38; *P*_adj_=0.60). Loneliness increased marginally (3.9 and 4.8; *P*=0.050), but not after correction for multiple comparisons (*P*_adj_=0.35), whereas anxiety, social network, quality of life, purpose in life and MMSE did not change across the intervention (all *P*≥0.25; **Table S4**).

### Longitudinal transcriptomic changes

The longitudinal analysis identified 30 DEGs in the MIG and 26 in the non-MIG. Five genes overlapped between the two groups: *GLA*, *PLAT*, *TXNIP*, and *ACSL1*, which showed consistent expression trends in both groups, whereas *CCL20* displayed opposite expression patterns (**Table S5**).

After correction for multiple testing, none of the genes identified in the MIG reached statistical significance. In contrast, five genes (*CCL20*, *CXCL3*, *OAS1*, *CD69*, and *IL36G*) showed significant longitudinal changes in the non-MIG, displaying an overall downregulation pattern. To further characterize the longitudinal expression patterns of these five genes, linear mixed-effects models were fitted to assess temporal trajectories across the four time points. In the non-MIG group, three genes (*OAS1*, *CXCL3*, and *CCL20*) showed significant temporal trends (*P*=0.019, *P*=0.027, and *P*=0.026, respectively), all displaying a decreasing expression pattern over time (**Figure 2**). Of particular interest, *CCL20* showed opposite expression trends: its expression increased in the MIG, although this change did not remain significant after multiple test correction (log_2_FC=0.49, *P*=0.029, *P_adj_*=0.5), whereas it decreased significantly in the non-MIG (log_2_FC=-1.55, *P*=1.133×10^-8^; *P_adj_*=1.70×10^-6^); **Figure 2, Table S5**.

**Figure 2.**
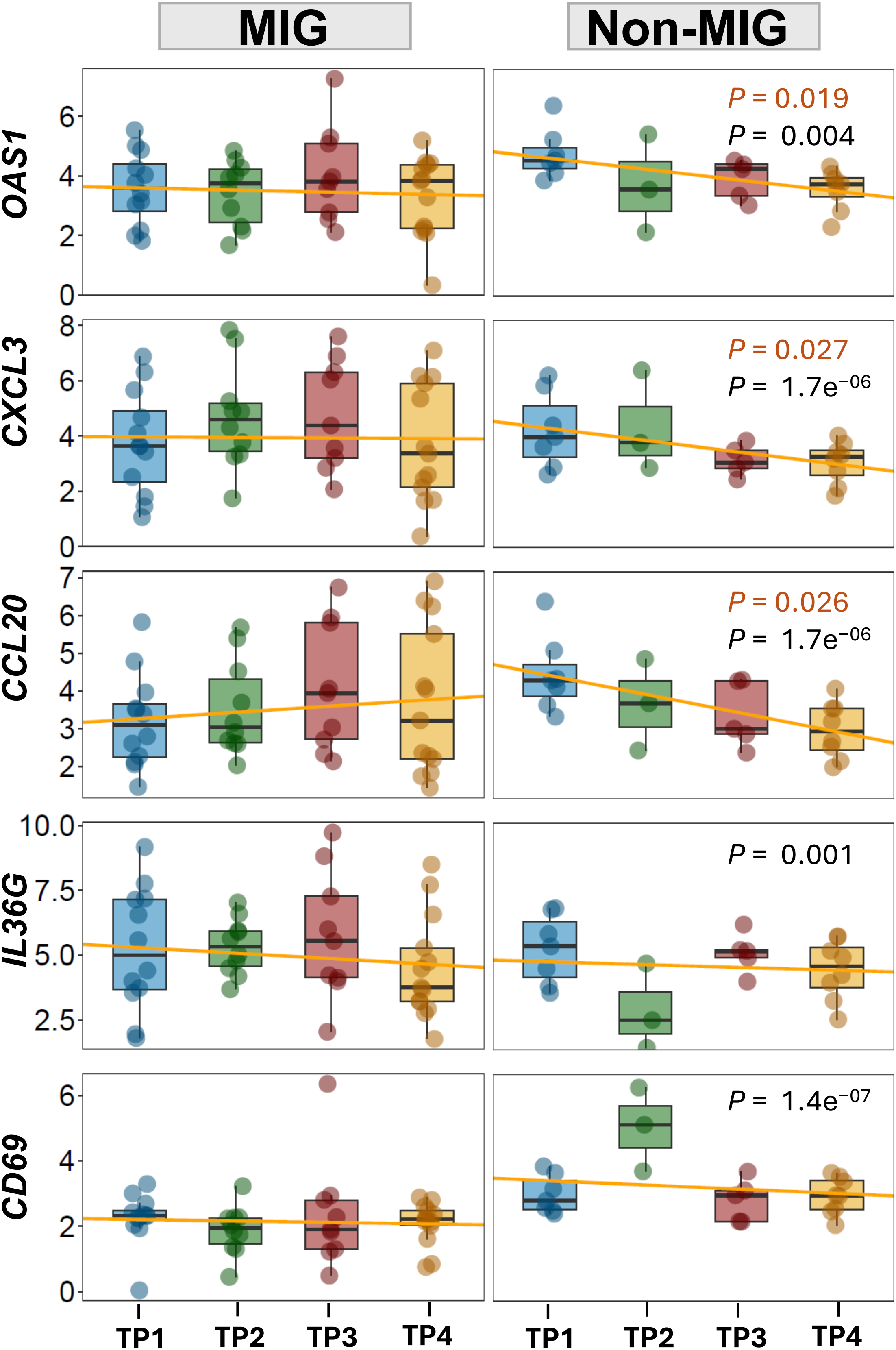
Longitudinal expression trajectories of five selected genes in the MIG and non-MIG groups.

In addition to the group-specific analyses, a joint longitudinal analysis including both the MIG and non-MIG groups was performed. In this analysis, *CCL20* was the only gene showing a statistically significant longitudinal change in expression trajectory between the MIG and non-MIG groups over the study period.

### Time point pairwise comparisons

To further characterize the temporal expression patterns identified in the longitudinal analysis, pairwise comparisons between specific sampling time points were performed. While the overall longitudinal analysis captures expression trajectories across the study period, these comparisons provide a more detailed assessment of transcriptomic differences between individual time points.

Principal component analysis (PCA) was performed to explore changes in transcriptomic profiles across the four sampling time points in the MIG and the non-MIG (**Figure 3A**). The first two principal components accounted for 41–71% (PC1) and 16–28% (PC2) of the variance, respectively, in the MIG, and 40–72% (PC1) and 10–33% (PC2) in the non-MIG. Overall, the PCA plots showed some overlap between samples collected at the different time points in both groups. However, the MIG generally displayed higher dispersion across samples, particularly in the comparisons involving TP1 and TP2, TP2 and TP3, and TP1 and TP4. In contrast, samples from the non-MIG tended to show more compact distributions, although individual variability was also evident. This pattern suggests greater variability in the distribution of transcriptomic profiles in the MIG, although the extent of this dispersion varied across time-point comparisons.

**Figure 3.**
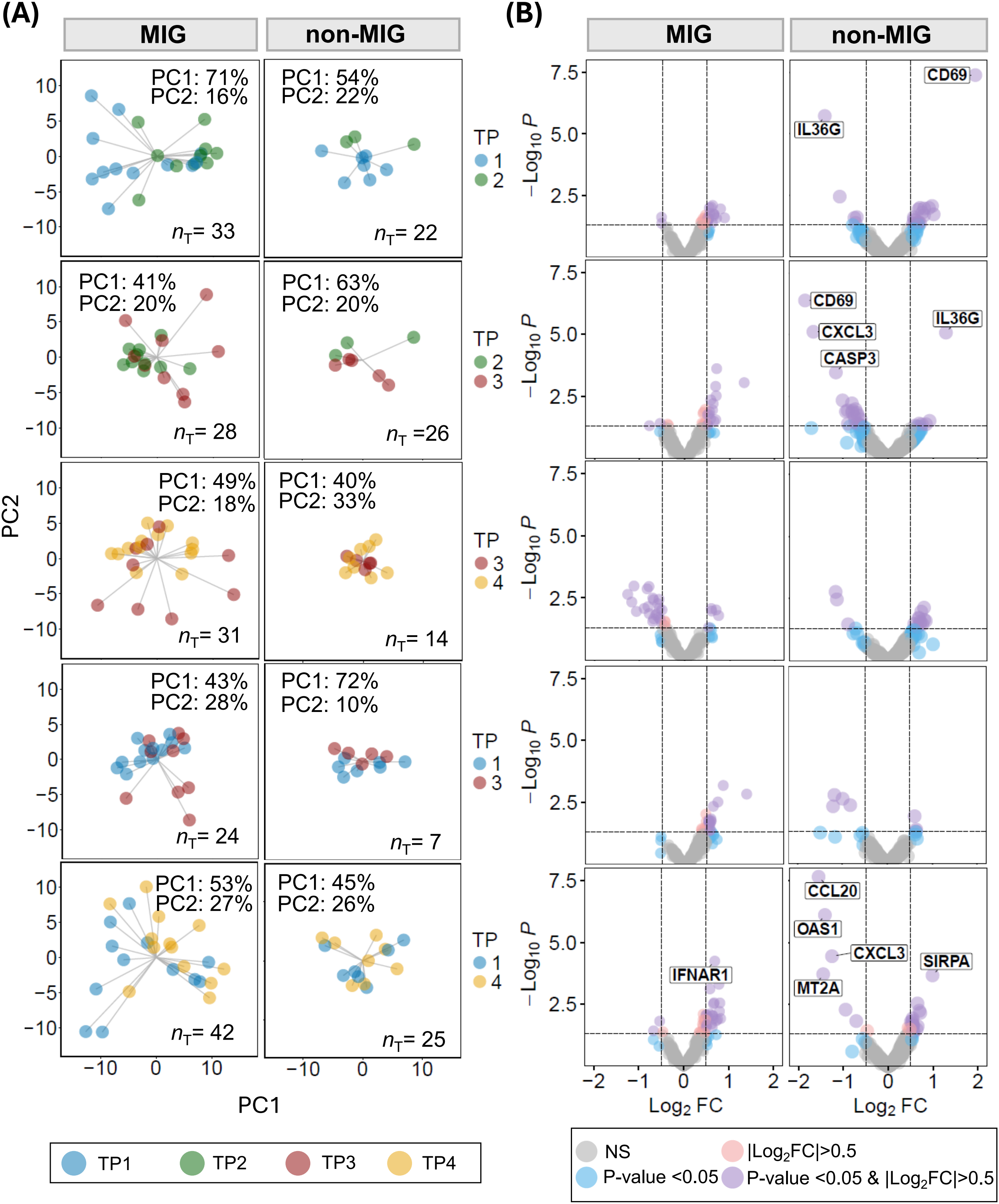
Longitudinal transcriptomic profiles in the MIG and non-MIG groups across five pairwise comparisons (TP1 *vs*. TP2, TP2 *vs*. TP3, TP3 *vs*. TP4, TP1 *vs*. TP4, and TP1 *vs*. TP3). (A) Principal component analysis (PCA) plots. Each point represents a sample, colored according to sampling time point, and lines connect samples from the same participant. Percentages indicate the variance explained by each principal component. The number of transcripts (*n*_T_) is indicated for each comparison and corresponds to the colored dots in the volcano plots. (B) Volcano plots showing log_2_FC against - log_10_ *P*-values. Violet points represent genes with both significant *P*-values (<0.05) and |Log_2_FC|>0.5, pink points represent genes with significant *P*-values (<0.05), blue points represent genes with |Log_2_FC|>0.5; and grey points represent non-significant genes.

Volcano plots were used to examine differential transcript expression in the five pairwise comparisons (TP1 *vs*. TP2, TP2 *vs*. TP3, TP3 *vs*. TP4, TP1 *vs*. TP4, and TP1 *vs*. TP3) in each group (**Figure 3B, Table S6**). The distribution of expression changes varied across comparisons and between groups. Notably, the number of transcripts showing nominally significant expression changes (*P*<0.05) was consistently higher in the MIG than in the non-MIG across all five comparisons (33 *vs*. 22, 28 *vs*. 26, 31 *vs*. 14, 42 *vs*. 25, and 24 *vs*. 7, respectively). In the MIG, the TP1 *vs*. TP2 and TP2 *vs*. TP3 comparisons showed a relatively limited number of transcripts with more pronounced changes. In contrast, the TP3 *vs*. TP4 and TP1 *vs*. TP4 comparisons displayed more evident signals in the negative and positive log_2_FC ranges, respectively. The TP1 *vs*. TP3 comparison also showed a subset of transcripts with positive fold changes. In the non-MIG group, the number of transcripts showing changes was lower overall, and the direction of expression changes differed from that observed in the MIG in several comparisons. Several transcripts showed pronounced changes, particularly in comparisons involving TP1, with signals observed in both directions. Notably, the TP1 *vs*. TP4 comparison showed several transcripts with negative fold changes and relatively high statistical significance. These results indicate that the temporal patterns of transcript expression differed between the two groups, involving both the number and direction of expression changes across specific time-point comparisons.

In the MIG, *IFNAR1* was the only gene showing a significant expression change in the pairwise comparison between TP1 and TP4 after adjustment for multiple testing (*P*_adj_<0.05); **Figure 3B (Table S6)**. This gene did not reach statistical significance in the corresponding comparison in the non-MIG.

### Between-group transcriptomic differences across time points

The number and direction of transcripts showing differential expression between the MIG and the non-MIG varied across sampling time points (**Figure S1, Table S7**). At TP1, 11 transcripts were identified, with eight showing higher and three showing lower expression in MIG relative to non-MIG. In TP2, the number of differentially expressed transcripts increased substantially (34 in total: 9 with higher and 25 with lower expression in MIG), followed by TP3, where 32 transcripts were identified, evenly distributed between 17 with higher and 15 with lower expression. By TP4, the higher number of DE transcripts was found to increase to 37 transcripts (18 with higher and 19 with lower expression in MIG).

### Module analysis

The WGCNA analysis of MIG expression data identified seven co-expression modules (**Figure 4A**). Module-trait correlation analysis revealed two modules significantly associated with the TP1–TP4 temporal expression pattern, both showing positive correlations with the global overexpression pattern in TP4. These were the turquoise module, represented by the hub gene *ACSL1* (*P_adj_*=0.0018), and the red module, represented by the hub gene *RAB7A* (*P_adj_*=6.8×10^−3^). Pathway enrichment analysis of the genes belonging to these two modules identified significant overrepresentation of neutrophil degranulation for the *ACSL1* module (Reactome: R-HSA-6798695) and macroautophagy (GO:0016236) in the *RAB7A* module (**Figure 4B, Table S8**).

**Figure 4.**
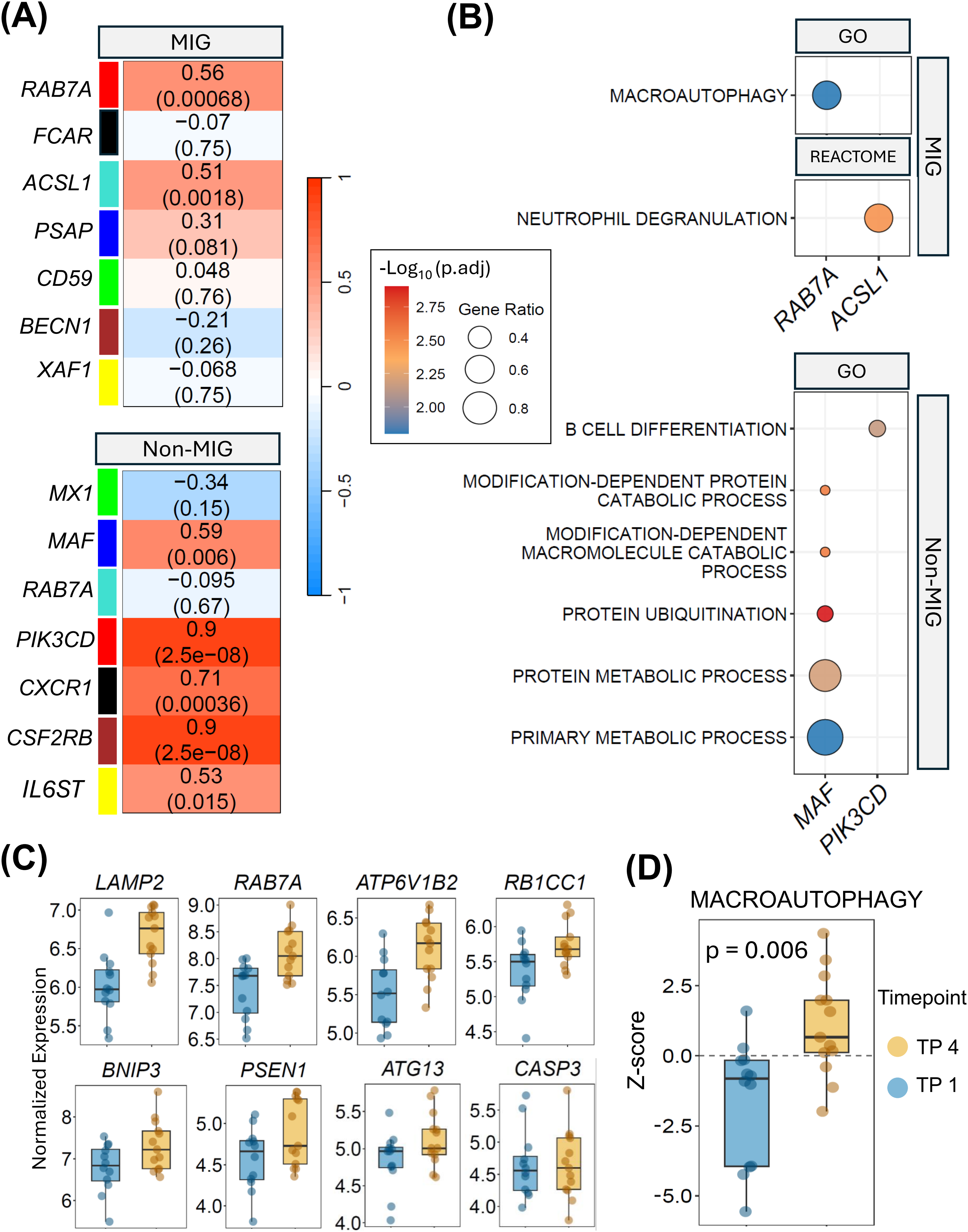
Co-expression analysis in MIG and Non-MIG. (A) Correlation and *P*-value heatmap obtained from the co-expression analysis in the TP1 *vs*. TP4 comparison. Upper values correspond to the correlation with TP4, and *P*-values are shown in brackets. (B) Pathway enrichment analysis using GO and Reactome databases. (C) Boxplots of the enriched genes from the *RAB7A* module in the macroautophagy pathway. (D) GSVA Z-score enrichment score calculated using the eight genes belonging to the macroautophagy pathway.

Further examination of the genes contributing to the macroautophagy enrichment identified eight genes: *ATG13*, *ATP6V1B2*, *BNIP3*, *CASP3*, *LAMP2*, *PSEN1*, *RAB7A*, and *RB1CC1* (**Figure 4C**). These genes are associated with different components of the autophagy-lysosomal system, including autophagosome initiation and formation (*RB1CC1* and *ATG13*), mitochondrial quality control (*BNIP3*), autophagosome-lysosome trafficking (*RAB7A*), and lysosomal function and degradation (*LAMP2*, *ATP6V1B2*, and *PSEN1*). All eight genes showed positive gene significance (GS) values and positive log_2_FC in the TP4 *vs*. TP1 comparison, indicating a positive association with the temporal phenotype and higher expression at TP4. The z-scores calculated using these 8 genes related to macroautophagy also revealed statistical significance between TP1 and TP4 in MIG patients (**Figure 4D**).

The WGCNA analysis of non-MIG expression data identified seven co-expression modules (**Figure 4A**). Module-trait correlation analysis revealed five modules significantly associated with the TP1–TP4 temporal expression pattern. These were the blue module, represented by the hub gene *MAF* (*P*=6.04×10^−3^), the red module, represented by the hub gene *PIK3CD* (*P*=2.5×10^−8^), the black module, represented by the hub gene *CXCR1* (*P*=3.6×10^−4^), the brown module, represented by the hub gene *CSF2RB* (*P*=2.5×10^−8^); and the yellow module, represented by the hub gene *IL6ST* (*P*=0.015). Pathway enrichment analysis of the genes belonging to these significant modules identified significant overrepresentation of GO pathways only for the *MAF* module (protein ubiquitination; GO:0016567, modification-dependent protein catabolic process; GO:0019941, modification-dependent macromolecule catabolic process; GO: 0043632, protein metabolic process; GO:0019538 and primary metabolic process; GO: 0044238) and for the *PIK3CD* module (B cell differentiation; GO:0030183) (**Figure 4B, Table S8**). Remarkably, no significant enrichment of autophagy-related pathways was detected in the non-MIG group.

## Discussion

The longitudinal transcriptomic analysis revealed distinct expression patterns in the MIG and non-MIG. Particularly noteworthy was the opposite expression pattern of *CCL20*, which increased between TP1 and TP4 in the MIG but decreased in the non-MIG. Given its role in immune-cell recruitment and inflammatory signalling [42], this divergence may reflect differences in immune-related responses between groups.

The temporal expression patterns observed in the volcano plots, including the variation in the number and direction of expression changes across pairwise comparisons, further highlighted the distinct transcriptomic profiles of the two groups over the intervention period. These findings can be considered in the context of previous findings on music-related transcriptomic responses [6].

The higher number of transcripts showing changes across the pairwise comparisons in the MIG, together with the greater dispersion observed in its PCA profiles, suggests higher transcriptomic variability over time in participants exposed to the musical workshops. This pattern was not observed to the same extent in the non-MIG, which generally showed fewer transcripts with changes and more compact PCA distributions. Importantly, the differences between groups were not restricted to the number of transcripts involved, but also concerned the direction of expression changes. The distinct patterns of upregulation and downregulation across comparisons suggest that the two groups followed different temporal transcriptomic trajectories.

Consistent with this time-dependent pattern, between-group comparisons revealed a progressive increase in the number of differentially expressed transcripts from TP1 to TP4. Although the number of differentially expressed transcripts remained relatively similar between TP2 and TP3, the overall trend indicated increasingly pronounced differences in gene expression over time, with the most marked divergence observed at TP4. However, it is worth noting that TP2 and TP3 also corresponded to the time points with the smallest sample sizes (**Table 1**) potentially limiting the statistically significant results.

Another relevant finding from the pairwise comparison was the increase in *IFNAR1* expression in the MIG, which was the only gene retaining statistical significance after adjustment for multiple testing in the TP1 *vs*. TP4 comparison. *IFNAR1* encodes a subunit of the type I interferon receptor and plays a key role in innate immune signalling. Previous experimental studies have implicated this pathway in secondary brain injury. Karve et al. [43] showed that disruption of type I interferon signalling in hematopoietic cells improved outcomes following TBI, while Zhang et al. [44] reported reduced brain damage following cerebral ischemia after *IFNAR1* deficiency or blockade. More recently, Todd et al. [45] demonstrated that microglial type I interferon signalling contributes to synaptic engulfment and neuronal loss following TBI.

These findings highlight the relevance of *IFNAR1*-mediated signalling in neuroinflammatory processes associated with ABI. However, since inhibition of this pathway has been associated with neuroprotective effects in experimental models, the increased *IFNAR1* expression observed in the present study should not be interpreted as evidence of neuroprotection. Rather, it may reflect changes in immune-related signalling over the intervention period. Furthermore, as gene expression was assessed in saliva, these findings cannot be directly extrapolated to immune processes occurring within the CNS. Of particular interest, WGCNA identified two co-expression modules significantly associated with the TP1-TP4 temporal expression pattern in the MIG group. These modules, represented by the hub genes *ACSL1* and *RAB7A*, were positively correlated with the TP4 phenotype and showed significant enrichment of pathways related to neutrophil degranulation and macroautophagy, respectively.

The enrichment of macroautophagy-related genes points to a coordinated transcriptional response involving the autophagy-lysosomal system over the study period. Among these genes, *RB1CC1* and *ATG13* encode components of the ULK1 initiation complex, which plays a central role in autophagy initiation and autophagosome formation [46]. *BNIP3* is a mitochondrial receptor involved in selective mitochondrial autophagy (mitophagy), linking mitochondrial quality control to the autophagic machinery [47]. Other genes are associated with different stages of autophagic and lysosomal processing: *RAB7A* contributes to vesicular trafficking and autophagosome-lysosome fusion, while *LAMP2* and *ATP6V1B2* are involved in lysosomal membrane function and acidification, respectively [48]. *PSEN1* has also been implicated in the regulation of lysosomal acidification and autophagic degradation [49, 50]. Finally, *CASP3*, a key executioner of apoptosis, may reflect the crosstalk between autophagic and apoptotic processes [51]. Among these genes, *RAB7A* may be of particular interest, as it was also identified as the hub gene of the module, indicating a central position within the co-expression network. Together with its established role in autophagosome–lysosome trafficking, this finding highlights *RAB7A* as a particularly relevant candidate in the temporal transcriptional changes observed between TP1 and TP4. Notably, all eight genes contributing to this enrichment showed positive gene significance values and positive log_2_FC in the TP4 *vs*. TP1 comparison, indicating higher expression at TP4. No significant enrichment of autophagy-related pathways was detected in the non-MIG group.

Autophagy and lysosomal pathways are essential for maintaining cellular homeostasis through the removal and recycling of damaged intracellular components, including dysfunctional mitochondria. This is particularly relevant in the context of ABI, in which mitochondrial dysfunction, oxidative stress, and inflammatory responses may compromise cellular integrity. Indeed, alterations in autophagy have been extensively described following different forms of acute brain injury, including TBI and cerebral ischemia, although their consequences may vary depending on injury severity, cell type, and the capacity to maintain autophagic flux [52, 53]. Thus, the observed expression pattern may reflect changes in cellular quality-control and stress-response mechanisms during the intervention period.

The enrichment of neutrophil degranulation in the *ACSL1*-associated module also points to changes in genes related to innate immune responses, which may be relevant in the inflammatory context of ABI.

Despite these longitudinal transcriptomic differences, the molecular findings were not accompanied by clear between-group differences in neuropsychological outcomes. Although positive cognitive results have been reported following music-based interventions initiated after stroke and TBI [54, 55], participants of EUTERPE_adn were already in chronic stages of ABI, which may partly account for the absence of detectable changes in the cognitive measures. However, we observed that semantic fluency was the only cognitive measure with a Group × Moment interaction (*P*=0.046), although this did not survive correction for multiple comparisons. Scores remained stable in the MIG between M2 and M3 (12.2 and 12.0 words), whereas they declined in the non-MIG (16.1 and 10.6 words). This pattern is compatible with a protective effect of musical activity on verbal fluency and is consistent with evidence showing that older musicians produce more words than non-musicians in phonemic and semantic fluency tasks [56]. In accordance, lifetime choir singing has been associated with better verbal fluency [57]. As the groups did not differ at M3 and phonemic fluency showed no group differences, this result needs to be confirmed in larger samples.

Regarding psychological outcomes, loneliness and social isolation have been associated with the CTRA, which includes decreased expression of type I interferon antiviral genes, such as the OAS family (Cole, 2019). Lower OAS1 expression has also been associated with genetic risk for Alzheimer’s disease [58]. Of note, OAS1 decreased in the non-MIG, who did not take part in the music sessions and in whom semantic fluency declined. Although these observations are of potential interest, the parallel changes in OAS1 expression and semantic fluency do not establish a relationship between immune-related transcription and cognitive performance. Moreover, in the absence of significant changes in the psychological questionnaire scores, they do not provide evidence of an association between the transcriptomic findings and changes in loneliness or social isolation. These potential relationships warrant direct investigation in larger cohorts.

Several limitations should be considered when interpreting these findings. First, the relatively limited sample sizes may have limited the statistical power to detect subtle expression changes and affected the stability of the co-expression and pathway enrichment analyses. Second, the clinical heterogeneity of participants with ABI, including differences in injury etiology and severity, may have contributed to inter-individual variability in gene expression. Third, as the intervention combined music listening, singing, and instrumental performance, the contribution of each component could not be disentangled. Furthermore, the absence of an active control intervention prevents the effects specifically attributable to music from being fully distinguished from those associated with social interaction or group participation. In addition, some questionnaires and saliva samples were missing, which reduced the number of participants available for the overall analysis. Finally, the use of a targeted gene-expression panel restricted the analysis to predefined transcripts, and the findings would benefit from validation in independent cohorts and through complementary molecular approaches.

To the best of current knowledge, this is the first study to investigate the longitudinal transcriptomic effects associated with a music-based intervention in the context of human health and disease, including ABI. The findings provide initial evidence of coordinated changes in gene expression and biological pathways related to autophagy-lysosomal function and innate immune responses over the intervention period. These observations offer preliminary insights into the molecular correlates of music-based interventions in this population and open new avenues for investigating the biological processes potentially associated with music-based rehabilitation. Further studies in larger, independent cohorts and using complementary molecular approaches will be essential to validate these findings and clarify their biological and clinical significance.

## Ethics approval and Consent to participate

Written informed consent was obtained from the legal guardians or responsible parties of all participating individuals. The study was approved by the Ethics Committee of the Xunta de Galicia (registration code: 2020/021C) and conducted in accordance with the principles outlined in the Declaration of Helsinki.

## Consent for publication

All participants have permitted the publication of the project’s findings.

## Author’s contribution

AS, LN, and FMT conceived the project and funding. AGC, AS, NeZM, and SVL carried out the transcriptomic analyses. AGP, Asam, CL, CM, CR, ER carried out the psychological and neuropsychological evaluation. AGC, AS, Asam, CR, NeZM, and SVL contributed to a critical discussion of the main findings and wrote the first draft of the study. All the authors critically reviewed the final version of the manuscript.

## Data Availability

All data produced in the present study are available upon reasonable request to the authors

## Acknowledgements

The authors would like to express their appreciation to the investigators and collaborators of the Sensogenomics network (sensogenomics.com; Sensogenomics Working Group; see Annex) and the eight partner institutions of the EUTERPE_adn project (https://euterpe-adn.com): the Fundación Instituto de Investigación Sanitaria de Santiago de Compostela (FIDIS), the Universidade do Minho – Centro de Investigação em Psicologia (CIPsi), Sarela (now “Dano Cerebral Santiago de Compostela”), AGADEA (Asociación Galega para a Axuda dos Enfermos con Demencias tipo Alzheimer), Santa Casa da Misericórdia do Porto, Fundação Casa da Música (Serviço Educativo), Músicos ao Vivo, and Alzheimer Portugal. We are also grateful to the nursing and laboratory staff at the Hospital Clínico Universitario de Santiago de Compostela for their invaluable dedication and support. This research project was made possible through access to the supercomputing infrastructure provided by the Galician Supercomputing Center (CESGA). The supercomputer FinisTerrae III and its permanent data storage system have been funded by the Spanish Ministry of Science and Innovation, the Galician Government, and the European Regional Development Fund (ERDF).

## Annex — Sensogenomics Working Group

Antonio Salas Ellacuriaga - PI; Federico Martinón-Torres - PI; Laura Navarro Ramón - Coordinator

### GenPoB/GenVip - Instituto de Investigación Sanitaria (IDIS) (alphabetic order)

Alba Camino Mera, Albert Padín Villar, Alberto Gómez Carballa, Alejandro Pérez López, Alicia Carballal Fernández, Ana Cotovad Bellas, Ana Isabel Dacosta Urbieta, Ana María Pastoriza Mourelle, Ana María Senín Ferreiro, Andrés Muy Pérez, Antía Rivas Oural, Antonio Justicia Grande, Antonio Piñeiro García, Anxela Cristina Delgado García, Belén Mosquera Pérez, Blanca Díaz Esteban, Carlos Durán Suárez, Carmen Curros Novo, Carmen Gómez Vieites, Carmen Rodríguez-Tenreiro Sánchez, Celia Varela Pájaro, Claudia Navarro Gonzalo, Cristina Serén Trasorras, Cristina Talavero González, Einés Monteagudo Vilavedra, Estefanía Rey Campos, Esther Montero Campos, Fernando Álvez González, Fernando Caamaño Viñas, Francisco García Iglesias, Gloria Viz Rodríguez, Hugo Alberto Tovar Velasco, Irene Álvarez Rodríguez, Irene García Zuazola, Irene Rivero Calle, Iria Afonso Carrasco, Isabel Ferreirós Vidal, Isabel Lista García, Isabel Rego Lijo, Iván Prieto Gómez, Iván Quintana Cepedal, Jacobo Pardo Seco, Jesús Eirís Puñal, José Gómez Rial, José Manuel Fernández García, José María Martinón Martínez, Julia Cela Mosquera, Julia García Currás, Julián Montoto Louzao, Lara Martínez Martínez, Laura Navarro Marrón, Lidia Piñeiro Rodríguez, Lorenzo Redondo Collazo, Lúa Castelo Martínez, Lucía Company Arciniegas, Luis Crego Rodríguez, Luisa García Vicente, Manuel Vázquez Donsión, María Dolores Martínez García, María Elena Gamborino Caramés, María Elena Sobrino Fernández, María José Currás Tuala, María Martínez Leis, María Soledad Vilas Iglesias, María Sol Rodriguez Calvo, María Teresa Autran García, Marina Casas Pérez, Marta Aldonza Torres, Marta Bouzón Alejandro, Marta Lendoiro Fuentes, Miriam Ben García, Miriam Cebey López, Montserrat López Franco, Narmeen Mallah, Natalia García Sánchez, Natalia Vieito Perez, Nour El Zahraa Mallah, Patricia Regueiro Casuso, Ricardo Suárez Camacho, Rita García Fernández, Rita Varela Estévez, Rosaura Picáns Leis, Ruth Barral Arca, Sandra Carnota Antonio, Sandra Viz Lasheras, Sara Pischedda, Sara Rey Vázquez, Sonia Marcos Alonso, Sonia Serén Fernández, Susana Rey García, Vanesa Álvarez Iglesias, Victoria Redondo Cervantes, Vanesa Álvarez Iglesias, Wiktor Dominik Nowak, Xabier Bello Paderne, Xabier Mazaira López

### Nursing volunteers (alphabetic order)

Alejandra Fernández Méndez, Ana Isabel Abadín Campaña, Ana María León Caamaño, Ana María Buide Illobre, Ángeles Mera Cores, Carmen Nieves Vastro, Carolina Suarez Crego, Concepción Rey Iglesias, Cristina Candal Regueira, Dolores Barreiro Puente, Elvira Rodríguez Rodríguez, Eugenia González Budiño, Eva Rey Álvarez, Fernando Rodríguez Gerpe, Gemma Albela Silva, Isabel Castro Pérez, Isabel Domínguez Ríos, José Ángel Fernández de la Iglesia, José Cruces Vázquez, José Luis Cambeiro Quintela, José Ramón Magariños Iglesias, Julia Rey Brandariz, Julio Abel Fernández López, Luisa García Vicente, Manuel González Lito, Manuel González Lijó, Manuela Pérez Rivas, Margarita Turnes Paredes, María Aurora Méndez López, María Begoña Tomé Arufe, María Campos Torres, María del Carmen Baloira Nogueira, María del Carmen García juan, María Esther Moricosa García, María Luz Chao Jarel, María Martínez Leis, María Mercedes Jiménez Santos, María Salomé Buide Illobre, María Victoria López Pereira, Mercedes Jorge González, Mercedes Isolina Rodríguez Rodríguez, Miren Payo Puente, Natalia Carter Domínguez, Olga María Reyes González, Pilar Mera Rodríguez, Purificación Sebio Brandariz, Salomé Quintáns lago, Yolanda Rodríguez Taboada, María Pereira Grau.

### Other volunteers (alphabetic order)

Alba Arias Gómez, Alejandro Moreno Díaz, Ana Arca Marán, Astro González Guirado, Brais García Iglesias, Carlos Sánchez Rubín, Carmen Otero de Andrés, Clara Pérez Errazquin Barrera, Claudia Rey Posse, Cristina Rojas García, Eduardo Xavier Giménez Bargiela, Elena Gloria Morales García, Fabio Izquierdo García Escribano, Gabriel Guisande García, Jaime López Martín, Lara Pais Ramiro, Lucía Rico Montero, Luís Estévez Martínez, Manuel Estévez Casal, María Aránzazu Palomino Caño, María Rubio Valdés, Marisol Nogales Benítez, Miryam Tilve Pérez, Nuria Villar Muiños, Pablo Del Cerro Rodríguez, Pablo Pozuelo Martínez Cardeñoso, Salma Ouahabi El Ouahabi, Santiago Vázquez Calvach

## Supplementary Data

Table S1. CANTAB outcome measures. Key outcome measures recommended by the test developer (Cambridge Cognition). Higher values indicate poorer performance for all measures.

Table S2. Baseline comparison between trial participants with and without transcriptomic data. Mean (SD) [n]. p, Mann-Whitney test.

Table S3. Cognitive outcomes of the participants with transcriptomic data (*n* = 23). Models: outcome ∼ Group × Moment + reference score + M0 MMSE + (1 | participant). Reference moment M0 for CANTAB (outcomes M1–M3) and M1 for verbal fluency (outcomes M2–M3). F tests with Kenward-Roger degrees of freedom; FDR, Benjamini–Hochberg across the eight outcomes. Lower values indicate better performance for CANTAB measures and higher values for verbal fluency. *Singular fit (random-intercept variance estimated as zero).

Table S4. Questionnaires and MMSE in the MIG. Models: score ∼ Moment + M0 MMSE + (1 | participant); MMSE model without the MMSE covariate. EMM, estimated marginal mean; B, change from M0 to M3 with Kenward-Roger degrees of freedom. FDR, Benjamini–Hochberg across the seven scales. No comparison with the non-MIG was possible (two participants with M3 questionnaires).

Table S5. Differential expression analysis results in the longitudinal analysis in MIG and Non-MIG.

Table S6. Differential expression analysis results in the pairwise comparisons (TP1 *vs*. TP2, TP2 *vs*. TP3, TP3 *vs*. TP4, TP1 *vs*. TP3, TP1 *vs*. TP4) for MIG and Non-MIG.

Table S7. Differential expression analysis results in the timepoint comparisons between groups (TP1 in MIG *vs*. Non-MIG, TP2 in MIG *vs.* Non-MIG, TP3 in MIG *vs*. Non-MIG, TP4 in MIG *vs.* Non-MIG).

Table S8. Differentially activated pathways in MIG and Non-MIG in the comparison TP1 *vs*. TP4 using GO and Reactome Databases.

Figure S1. Between-group transcriptomic differences across sampling time points. Volcano plots showing differential transcript expression between the MIG and the non-MIG at TP1 and TP4. (A) PCA plots. Percentages indicate the variance explained by each principal component. (B) Volcano plots showing log_2_FC against - log_10_ *P*-values in both comparisons.

## References

[1] L. Navarro, A. Gómez-Carballa, S. Pischedda, J. Montoto-Louzao, S. Viz-Lasheras, A. Camino-Mera, T. Hinault, F. Martinón-Torres, A. Salas, Sensogenomics of music and Alzheimer’s disease: An interdisciplinary view from neuroscience, transcriptomics, and epigenomics, Front Aging Neurosci 15 (2023) 1063536.

[2] S. Koelsch, Music-evoked emotions: principles, brain correlates, and implications for therapy, Ann N Y Acad Sci 1337 (2015) 193–201.

[3] L. Navarro, N. Mallah, J. Pardo-Seco, A. Gómez-Carballa, S. Pischedda, W. Nowak, E. Segura, A. Rodríguez-Fornells, F. Martinón-Torres, A. Salas, Systematic review and meta-analysis reveal positive therapeutic effects of music in brain damage rehabilitation, Front. Integr. Neurosci. 20 (2026) 1720473.

[4] L. Navarro, F. Martinón-Torres, A. Salas, Sensogenomics and the biological background underlying musical stimuli: Perspectives for a new era of musical research, Genes (Basel) 12(9) (2021) 1454.

[5] A. Gómez-Carballa, L. Navarro, J. Pardo-Seco, X. Bello, S. Pischedda, S. Viz-Lasheras, A. Camino-Mera, M.J. Currás, I. Ferreiros, N. Mallah, S. Rey-Vázquez, L. Redondo, A. Dacosta-Urbieta, F. Caamano-Vina, I. Rivero-Calle, C. Rodríguez-Tenreiro, F. Martinón-Torres, A. Salas, Music compensates for altered gene expression in age-related cognitive disorders, Sci. Rep. 13(1) (2023) 21259.

[6] A. Gómez-Carballa, L. Navarro, N. Mallah, X. Bello, S. Pischedda, S. Viz-Lasheras, M.J. Currás, I. Ferreirós-Vidal, N. Mallah, J. Montoto-Louzao, A. Camino-Mera, L. Castelo-Martínez, S. Rey-Vázquez, L. Redondo, A. Dacosta-Urbieta, I. Rivero-Calle, C. Rodriguez-Tenreiro, F. Martinón-Torres, A. Salas, S.W. Group, Music elicits different gene expression responses in the buccal cavity of age-related cognitive disorders patients and healthy controls, Front. Aging Neurosci. 23(17) (2025) 1622816.

[7] L. Castelo-Martínez, N. Mallah, A. Cavenaghi, L. Navarro, F. Martinón-Torres, A. Gómez-Carballa, A. Salas, Harmonizing the oral-brain axis: Music-induced microbiota shifts in age-related cognitive disorders and healthy aging, medRxiv (2025) doi.org/ 10.1101/2025.07.29.25332408.

[8] A. Cavenaghi, N.E.Z. Mallah, L. Navarro, F. Martinon-Torres, A. Gomez-Carballa, A. Salas, Decoding the peripheral transcriptomic and meta-genomic response to music in autism spectrum disorder via saliva-based RNA sequencing, Front Mol Biosci 12 (2025) 1696704.

[9] A. Gómez-Carballa, S. Pischedda, N.E.Z. Mallah, W. Nowak, F. Martinón-Torres, L. Navarro, A. Salas, Shared transcriptomic and epigenomic signatures between traumatic brain injury and music exposure: an integrative proof of concept, ASN Neuro 18(1) (2026) 2691563.

[10] A. Salas, L. Navarro, F. Martinón-Torres, A. Gómez-Carballa, Beyond behavioral studies: Exploring the multi-omics impact of music on human health.: Comment on Can arts-based interventions improve health? A conceptual and methodological critique by Martin Skov and Marcos Nadal, Phys. Life Rev. 56 (2025) 91–93.

[11] N.E.-Z. Mallah, L. Navarro, T. Sobrino, A. Ouro, F. Martinón-Torres, A. Gómez-Carballa, A. Salas, Behavioral, neurobiological, and physiological effects of music exposure in murine models: A systematic review, Res Sq (2026).

[12] A. Camino-Mera, M.J. Currás-Tuala, N.E.Z. Mallah, J. Pardo-Seco, C. Martínez-Cadenas, L. Navarro, C. Pena, S.B. Bravo, F. Martinón-Torres, A. Gómez-Carballa, A. Salas, A prospective multi-cohort study identifies reproducible molecular responses to musical stimulation in the human tear proteome, BioRxiv (2026).

[13] L. Navarro, N. Mallah, W. Nowak, J. Pardo-Seco, A. Gómez-Carballa, S. Pischedda, F. Martinón-Torres, A. Salas, The effect of music interventions in autism spectrum disorder: A systematic review and meta-analysis, Front Integr Neurosci 12(9) (2025) 10.3389/fnint.2025.1673618.

[14] R. Blesa, M. Pujol, M. Aguilar, P. Santacruz, I. Bertran-Serra, G. Hernandez, J.M. Sol, J. Pena-Casanova, N.G.N.o. Cognitive, D. Functional Instruments for, Clinical validity of the ‘mini-mental state’ for Spanish speaking communities, Neuropsychologia 39(11) (2001) 1150–7.

[15] M.F. Folstein, S.E. Folstein, P.R. McHugh, “Mini-mental state”. A practical method for grading the cognitive state of patients for the clinician, J Psychiatr Res 12(3) (1975) 189–98.

[16] L. Larraga, P. Saz, M.E. Dewey, G. Marcos, A. Lobo, Z. Workgroup, Validation of the Spanish version of the EURO-D scale: an instrument for detecting depression in older people, Int J Geriatr Psychiatry 21(12) (2006) 1199–205.

[17] M.J. Prince, F. Reischies, A.T. Beekman, R. Fuhrer, C. Jonker, S.L. Kivela, B.A. Lawlor, A. Lobo, H. Magnusson, M. Fichter, H. van Oyen, M. Roelands, I. Skoog, C. Turrina, J.R. Copeland, Development of the EURO-D scale--a European, Union initiative to compare symptoms of depression in 14 European centres, Br J Psychiatry 174 (1999) 330–8.

[18] M. Márquez-González, A. Losada, V. Fernández-Fernández, N.A. Pachana, Psychometric properties of the Spanish version of the Geriatric Anxiety Inventory, Int Psychogeriatr 24(1) (2012) 137–44.

[19] N.A. Pachana, G.J. Byrne, H. Siddle, N. Koloski, E. Harley, E. Arnold, Development and validation of the Geriatric Anxiety Inventory, Int Psychogeriatr 19(1) (2007) 103–14.

[20] J. de Jong-Gierveld, F. Kamphuis, The development of a Rasch-type loneliness scale, Appl Psychol Meas 9(3) (1985) 289–299.

[21] J. Buz, D. Perez-Arechaederra, Psychometric properties and measurement invariance of the Spanish version of the 11-item De Jong Gierveld loneliness scale, Int Psychogeriatr 26(9) (2014) 1553–1564.

[22] J. Lubben, E. Blozik, G. Gillmann, S. Iliffe, W. von Renteln Kruse, J.C. Beck, A.E. Stuck, Performance of an abbreviated version of the Lubben Social Network Scale among three European community-dwelling older adult populations, Gerontologist 46(4) (2006) 503–13.

[23] M. Hyde, R.D. Wiggins, P. Higgs, D.B. Blane, A measure of quality of life in early old age: the theory, development and properties of a needs satisfaction model (CASP-19), Aging Ment Health 7(3) (2003) 186–94.

[24] G. Pérez-Rojo, N. Martín, C. Noriega, J. López, Psychometric properties of the CASP-12 in a Spanish older community dwelling sample, Aging Ment Health 22(5) (2018) 700–708.

[25] C.D. Ryff, Happiness is everything, or is it? Explorations on the meaning of psychological well-being, J Pers Soc Psychol 57(6) (1989) 1069–1081.

[26] D. Diaz, R. Rodriguez-Carvajal, A. Blanco, B. Moreno-Jimenez, I. Gallardo, C. Valle, D. van Dierendonck, [Spanish adaptation of the Psychological Well-Being Scales (PWBS)], Psicothema 18(3) (2006) 572–7.

[27] D. Müllensiefen, B. Gingras, J. Musil, L. Stewart, The musicality of non-musicians: an index for assessing musical sophistication in the general population, PLoS One 9(2) (2014) e89642.

[28] T.W. Robbins, M. James, A.M. Owen, B.J. Sahakian, L. McInnes, P. Rabbitt, Cambridge Neuropsychological Test Automated Battery (CANTAB): a factor analytic study of a large sample of normal elderly volunteers, Dementia 5(5) (1994) 266–81.

[29] I. Contador, K. Almondes, B. Fernandez-Calvo, E. Boycheva, V. Puertas-Martin, J. Benito-Leon, F. Bermejo-Pareja, Semantic Verbal Fluency: Normative Data in Older Spanish Adults From NEDICES Population-Based Cohort, Arch Clin Neuropsychol 31(8) (2016) 954–962.

[30] J. Peña-Casanova, S. Quinones-Ubeda, N. Gramunt-Fombuena, M. Quintana-Aparicio, M. Aguilar, D. Badenes, N. Cerulla, J.L. Molinuevo, E. Ruiz, A. Robles, M.S. Barquero, C. Antunez, C. Martinez-Parra, A. Frank-Garcia, M. Fernandez, V. Alfonso, J.M. Sol, R. Blesa, N.S. Team, Spanish Multicenter Normative Studies (NEURONORMA Project): norms for verbal fluency tests, Arch Clin Neuropsychol 24(4) (2009) 395–411.

[31] M. Casals-Coll, G. Sánchez-Benavides, M. Quintana, R. Manero, T. Rognoni, L. Calvo, R. Palomo, F. Aranciva, F. Tmayo, J. Peña-Casanova, Spanish normative studies in young adults (NEURONORMA young adults project): norms for verbal fluency tests, Neurologia 28 (2013) 33–40.

[32] M.I. Love, W. Huber, S. Anders, Moderated estimation of fold change and dispersion for RNA-seq data with *DESeq2*, Genome Biol. 15(12) (2014) 550.

[33] D. Risso, J. Ngai, T.P. Speed, S. Dudoit, Normalization of RNA-seq data using factor analysis of control genes or samples, Nature biotechnology 32(9) (2014) 896–902.

[34] A. Bhattacharya, A.M. Hamilton, H. Furberg, E. Pietzak, M.P. Purdue, M.A. Troester, K.A. Hoadley, M.I. Love, An approach for normalization and quality control for NanoString RNA expression data, Briefings in bioinformatics 22(3) (2021).

[35] P. Langfelder, S. Horvath, WGCNA: an R package for weighted correlation network analysis, BMC Bioinform. 9(1) (2008) 1–13.

[36] S. Hänzelmann, R. Castelo, J. Guinney, GSVA: gene set variation analysis for microarray and RNA-seq data, BMC Bioinformatics 14 (2013) 7.

[37] The R Core Team, R: A Language and Enviroment for Statistical Computing, R Foundation for Statistical Computing, Vienna, Austria, 2025.

[38] D. Bates, M. Machler, B. Bolker, S. Walker, Fitting linear mixed-effects models using lme4, Journal of statistical software 67(1) (2015) 1–48.

[39] Y. Benjamini, Y. Hochberg, Controlling the false discovery rate: a practical and powerful approach to multiple testing, J. R. Stat. Soc. B 57 (1995) 289–300.

[40] R. Lenth, emmeans: Estimated marginal means, aka least-squares means. R package version 1.10.0, (2024).

[41] D. Lüdecke, M.S. Ben-Shachar, I. Patil, P. Waggoner, D. Makowski, performance: An R package for assessment, comparison and testing of statistical models, J Open Source Softw 6(60) (2021) 3139.

[42] E. Schutyser, S. Struyf, J. Van Damme, The CC chemokine CCL20 and its receptor CCR6, Cytokine Growth Factor Rev 14(5) (2003) 409–26.

[43] I.P. Karve, M. Zhang, M. Habgood, T. Frugier, K.M. Brody, M. Sashindranath, C.J. Ek, S. Chappaz, B.T. Kile, D. Wright, H. Wang, L. Johnston, M. Daglas, R.C. Ates, R.L. Medcalf, J.M. Taylor, P.J. Crack, Ablation of type-1 IFN signaling in hematopoietic cells confers protection following traumatic brain injury, eNeuro 3(1) (2016).

[44] M. Zhang, C.E. Downes, C.H.Y. Wong, K.M. Brody, P.L. Guio-Agulair, J. Gould, R. Ates, P.J. Hertzog, J.M. Taylor, P.J. Crack, Type-I interferon signalling through IFNAR1 plays a deleterious role in the outcome after stroke, Neurochem Int 108 (2017) 472–480.

[45] B.P. Todd, Z. Luo, M.J.E. Larson, P.J. Ferguson, A.G. Bassuk, E.A. Newell, Type I interferon signaling in microglia drives synaptic engulfment and neuronal loss following traumatic brain injury, Res Sq (2026).

[46] I.G. Ganley, H. Lam du, J. Wang, X. Ding, S. Chen, X. Jiang, ULK1.ATG13.FIP200 complex mediates mTOR signaling and is essential for autophagy, The Journal of biological chemistry 284(18) (2009) 12297–305.

[47] E. Adriaenssens, S. Schaar, A.S.I. Cook, J.F.M. Stuke, J. Sawa-Makarska, T.N. Nguyen, X. Ren, M. Schuschnig, J. Romanov, G. Khuu, L. Uoselis, M. Lazarou, G. Hummer, J.H. Hurley, S. Martens, Reconstitution of BNIP3/NIX-mitophagy initiation reveals hierarchical flexibility of the autophagy machinery, Nat Cell Biol 27(8) (2025) 1272–1287.

[48] W.W. Yim, N. Mizushima, Lysosome biology in autophagy, Cell Discov 6 (2020) 6.

[49] J.H. Lee, W.H. Yu, A. Kumar, S. Lee, P.S. Mohan, C.M. Peterhoff, D.M. Wolfe, M. Martinez-Vicente, A.C. Massey, G. Sovak, Y. Uchiyama, D. Westaway, A.M. Cuervo, R.A. Nixon, Lysosomal proteolysis and autophagy require presenilin 1 and are disrupted by Alzheimer-related PS1 mutations, Cell 141(7) (2010) 1146–58.

[50] J.H. Lee, M.K. McBrayer, D.M. Wolfe, L.J. Haslett, A. Kumar, Y. Sato, P.P. Lie, P. Mohan, E.E. Coffey, U. Kompella, C.H. Mitchell, E. Lloyd-Evans, R.A. Nixon, Presenilin 1 Maintains Lysosomal Ca(2+) Homeostasis via TRPML1 by Regulating vATPase-Mediated Lysosome Acidification, Cell Rep 12(9) (2015) 1430–44.

[51] H. Wu, X. Che, Q. Zheng, A. Wu, K. Pan, A. Shao, Q. Wu, J. Zhang, Y. Hong, Caspases: a molecular switch node in the crosstalk between autophagy and apoptosis, Int J Biol Sci 10(9) (2014) 1072–83.

[52] M.S. Wolf, H. Bayir, P.M. Kochanek, R.S.B. Clark, The role of autophagy in acute brain injury: A state of flux?, Neurobiol Dis 122 (2019) 9–15.

[53] C.M. Smith, Y. Chen, M.L. Sullivan, P.M. Kochanek, R.S. Clark, Autophagy in acute brain injury: feast, famine, or folly?, Neurobiol Dis 43(1) (2011) 52–9.

[54] T. Särkämo, M. Tervaniemi, S. Laitinen, A. Forsblom, S. Soinila, M. Mikkonen, T. Autti, H.M. Silvennoinen, J. Erkkila, M. Laine, I. Peretz, M. Hietanen, Music listening enhances cognitive recovery and mood after middle cerebral artery stroke, Brain : a journal of neurology 131(Pt 3) (2008) 866–76.

[55] S.T. Siponkoski, N. Martinez-Molina, L. Kuusela, S. Laitinen, M. Holma, M. Ahlfors, P. Jordan-Kilkki, K. Ala-Kauhaluoma, S. Melkas, J. Pekkola, A. Rodriguez-Fornells, M. Laine, A. Ylinen, P. Rantanen, S. Koskinen, J. Lipsanen, T. Sarkamo, Music Therapy Enhances Executive Functions and Prefrontal Structural Neuroplasticity after Traumatic Brain Injury: Evidence from a Randomized Controlled Trial, J Neurotrauma 37(4) (2020) 618–634.

[56] B. Fauvel, M. Groussard, J. Mutlu, E.M. Arenaza-Urquijo, F. Eustache, B. Desgranges, H. Platel, Musical practice and cognitive aging: two cross-sectional studies point to phonemic fluency as a potential candidate for a use-dependent adaptation, Front Aging Neurosci 6 (2014) 227.

[57] N. Moisseinen, A. Haavisto, S. Heimala, N. Martinez-Molina, B. Kleber, A.J. Sihvonen, T. Sarkamo, Neurocognitive and emotional benefits of choir singing and their mediating factors across adulthood, Aging Clin Exp Res 37(1) (2025) 272.

[58] N. Magusali, A.C. Graham, T.M. Piers, P. Panichnantakul, U. Yaman, M. Shoai, R.H. Reynolds, J.A. Botia, K.J. Brookes, T. Guetta-Baranes, E. Bellou, S. Bayram, D. Sokolova, M. Ryten, C. Sala Frigerio, V. Escott-Price, K. Morgan, J.M. Pocock, J. Hardy, D.A. Salih, A genetic link between risk for Alzheimer’s disease and severe COVID-19 outcomes via the OAS1 gene, Brain : a journal of neurology 144(12) (2021) 3727–3741.

