## Supplementary figures and images for "Longitudinal transcriptomic and neuropsychological profiling in acquired brain injury during music-based intervention: the EUTERPE_adn project"

### Figure S1

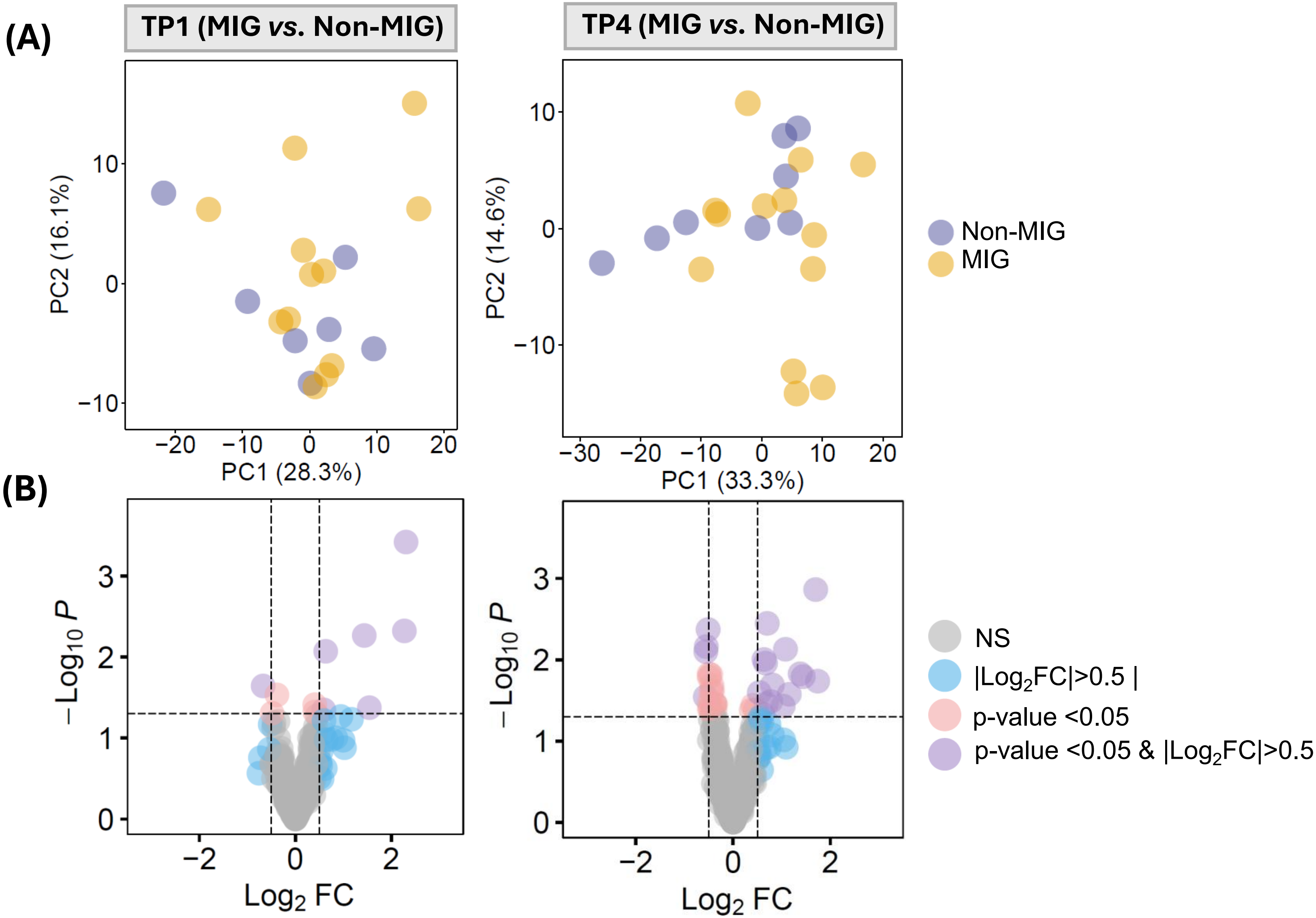

(A)
TP1 (MIG *vs.* Non-MIG)
PC2 (16.1%)
10
0
−10
−20
−10
0
10
20
PC1 (28.3%)
TP4 (MIG *vs.* Non-MIG)
PC2 (14.6%)
10
0
−10
−30
−20
−10
0
10
20
PC1 (33.3%)
Non-MIG
MIG
(B)
$-Log_{10}\ P$
3
2
1
0
−2
0
2
$Log_2$ FC
$-Log_{10}\ P$
3
2
1
0
−2
0
2
$Log_2$ FC
NS
|$Log_2$FC|>0.5 |
p-value <0.05
p-value <0.05 & |$Log_2$FC|>0.5
