## Supplementary material for "Longitudinal transcriptomic and neuropsychological profiling in acquired brain injury during music-based intervention: the EUTERPE_adn project": Table S1

**Table S1**. CANTAB outcome measures.

| **CANTAB task** | **Outcome measure** | **Definition** |
| --- | --- | --- |
| Spatial Working Memory (SWM) | Between errors | Number of times participants revisited a box in which a token had already been found, across the four-, six- and eight-token trials. |
|  | Strategy | Measure of the consistency of participants' search strategy across the six- and eight-token trials. Lower scores indicate more consistent and systematic search strategies. |
| Multitasking Test (MTT) | Total incorrect | Number of incorrect responses across all assessed trials. |
|  | Incongruency cost (median) | Difference in median response latency between incongruent and congruent trials, reflecting the additional processing time associated with conflicting information. |
|  | Multitasking cost (median) | Difference in median response latency between multitasking and single-task blocks, reflecting the additional time required to manage multiple task rules. |
|  | Median response latency | Median time from stimulus appearance to a correct response, across all assessed trials. |

Key outcome measures recommended by the test developer (Cambridge Cognition). Higher values indicate poorer performance for all measures.
