## Supplementary material for "Longitudinal transcriptomic and neuropsychological profiling in acquired brain injury during music-based intervention: the EUTERPE_adn project": Table S2

**Table S2.** Baseline comparison between trial participants with and without transcriptomic data.

| **Variable** | **Included (n = 23)** | **Other trial participants (n = 22)** | **p** |
| --- | --- | --- | --- |
| Age, years | 60.8 (14.3) [23] | 61.5 (12.6) [22] | 1.00 |
| Education, years | 10.5 (3.4) [22] | 12.9 (4.1) [21] | 0.096 |
| MMSE | 24.8 (4.6) [22] | 24.8 (6.9) [21] | 0.46 |
| EURO-D | 4.2 (3.2) [22] | 2.3 (2.2) [21] | 0.044 |
| GAI | 9.8 (7.0) [22] | 8.0 (5.3) [21] | 0.53 |
| De Jong Gierveld Loneliness Scale | 3.7 (3.1) [22] | 3.2 (3.7) [21] | 0.36 |
| LSNS-6 | 15.3 (5.1) [22] | 17.6 (7.6) [21] | 0.31 |
| Years since injury | 8.0 (6.2) [21] | 10.5 (9.4) [20] | 0.87 |
| SWM between errors (M0) | 27.5 (6.5) [22] | 23.9 (7.7) [19] | 0.12 |
| MTT total incorrect (M0) | 27.2 (16.0) [20] | 16.8 (13.3) [18] | 0.050 |

Mean (SD) [n]. p, Mann-Whitney test.
