## Supplementary material for "Longitudinal transcriptomic and neuropsychological profiling in acquired brain injury during music-based intervention: the EUTERPE_adn project": Table S3

**Table S3.** Cognitive outcomes (*n* = 23).

| **Outcome** | **n (MIG / non-MIG)** | **Group × Moment F (df)** | **p** | **FDR p** | **Difference at M3, MIG − non-MIG (95% CI)** |
| --- | --- | --- | --- | --- | --- |
| SWM between errors | 13 / 8 | 1.00 (2, 35.0) | 0.38 | 0.81 | 0.8 (−8.2 to 9.8) |
| SWM strategy* | 13 / 8 | 0.19 (2, 35.7) | 0.83 | 0.83 | −0.1 (−1.8 to 1.7) |
| MTT total incorrect | 11 / 8 | 0.28 (2, 30.6) | 0.76 | 0.83 | −0.4 (−12.0 to 11.2) |
| MTT incongruency cost, ms | 11 / 8 | 1.18 (2, 31.4) | 0.32 | 0.81 | 62.0 (−13.8 to 138.0) |
| MTT multitasking cost, ms | 11 / 8 | 0.42 (2, 31.1) | 0.66 | 0.83 | 61.4 (−98.6 to 222.0) |
| MTT median latency, ms | 11 / 8 | 0.93 (2, 30.3) | 0.41 | 0.81 | 59.5 (−86.7 to 206.0) |
| Phonemic fluency | 14 / 8 | 0.39 (1, 17.1) | 0.54 | 0.83 | 0.7 (−6.2 to 7.7) |
| Semantic fluency (animals) | 14 / 8 | 4.60 (1, 18.1) | 0.046 | 0.37 | 1.4 (−2.3 to 5.1) |

Models: outcome ~ Group × Moment + reference score + M0 MMSE + (1 | participant). Reference moment M0 for CANTAB (outcomes M1–M3) and M1 for verbal fluency (outcomes M2–M3). F tests with Kenward-Roger degrees of freedom; FDR, Benjamini–Hochberg across the eight outcomes. Lower values indicate better performance for CANTAB measures and higher values for verbal fluency. *Singular fit (random-intercept variance estimated as zero).
