## Supplementary material for "Longitudinal transcriptomic and neuropsychological profiling in acquired brain injury during music-based intervention: the EUTERPE_adn project": Table S4

**Table S4.** Questionnaires and MMSE in the MIG**.**

| **Outcome** | **n (M0 / M3)** | **M0, EMM** | **M3, EMM** | **Change, B (SE)** | **p** | **FDR p** |
| --- | --- | --- | --- | --- | --- | --- |
| GAI | 14 / 9 | 9.5 | 7.1 | −2.4 (2.9) | 0.43 | 0.60 |
| EURO-D | 14 / 9 | 4.2 | 4.9 | 0.7 (0.7) | 0.38 | 0.60 |
| De Jong Gierveld Loneliness Scale | 14 / 9 | 3.9 | 4.8 | 0.9 (0.4) | 0.050 | 0.35 |
| LSNS-6 | 14 / 9 | 15.8 | 17.6 | 1.9 (2.0) | 0.39 | 0.60 |
| CASP-12 | 14 / 5 | 34.8 | 32.9 | −1.9 (1.4) | 0.26 | 0.60 |
| Purpose in Life | 14 / 5 | 31.4 | 30.6 | −0.8 (3.9) | 0.84 | 0.93 |
| MMSE | 14 / 9 | 24.2 | 24.1 | −0.1 (1.4) | 0.93 | 0.93 |

Models: score ~ Moment + M0 MMSE + (1 | participant); MMSE model without the MMSE covariate. EMM, estimated marginal mean; B, change from M0 to M3 with Kenward-Roger degrees of freedom. FDR, Benjamini–Hochberg across the seven scales. No comparison with the non-MIG was possible (two participants with M3 questionnaires).
