## Supplementary Methods for "Longitudinal transcriptomic and neuropsychological profiling in acquired brain injury during music-based intervention: the EUTERPE_adn project"

Supplementary Methods: psychological and neuropsychological assessment

The following measures and assessments were administered to describe the participants' sociodemographic, cognitive, emotional, and physical characteristics.

**Psychological evaluation**

The Sociodemographic Questionnaire included age, sex, nationality, marital status, education level, and household composition, along with health history details, including the etiology and date of the brain injury, degree of disability, chronic conditions, and current medications. Medications were coded into classes that may influence immune and autophagy-related gene expression: antiepileptic drugs, antidepressants, antipsychotics, benzodiazepines, statins, and antithrombotic drugs.

Geriatric Anxiety Inventory is a 20-item self-report instrument developed by Pachana et al. [1] to assess anxiety symptoms in older adults. Items are rated using a dichotomous response format (agree/disagree), with a total score ranging from 0 to 20, where higher scores indicate greater anxiety symptom severity. The Spanish version was subsequently validated by Márquez-González et al. [2] and demonstrated good psychometric properties, with a Cronbach’s α of .91 for the total scale.

Lubben Social Network Scale (LSNS-6) is a brief self-report instrument developed by Lubben et al. [3] to assess social networks and identify individuals at risk of social isolation among older adults. The scale consists of six items divided into two dimensions: family networks and friendship networks, with three items each. Total scores range from 0 to 30, with higher scores indicating larger and more supportive social networks. The LSNS-6 demonstrated good internal consistency across the three samples of the original validation study, with a Cronbach’s alpha of .83 for the total scale.

De Jong Gierveld Loneliness Scale is a self-report instrument originally developed by de Jong-Gierveld and Kamphuis [4] to assess subjective feelings of loneliness. The scale consists of 11 items covering emotional and social loneliness. Items were answered on a five-point frequency scale (from never to always) and scored dichotomously; total scores range from 0 to 11, with higher scores indicating greater levels of loneliness. The Spanish version was validated by Buz and Pérez-Arechaederra [5]. The Rasch analysis supported the scale's essentially unidimensional structure, explaining approximately 60% of the raw variance. Item reliability was 0.99, while person reliability was .65. Person raw score reliability was 0.71.

Quality of life (CASP) scale was originally developed by Hyde et al. [6] as a measure of quality of life in older adults. The original instrument, CASP-19, consists of 19 items covering four domains: Control, Autonomy, Self-realization, and Pleasure. Subsequently, a shortened 12-item version (CASP-12) was developed for use in the Survey of Health, Ageing and Retirement in Europe (SHARE) [7]. The Spanish version of the CASP-12 was validated by Pérez-Rojo et al. [8] in a sample of community-dwelling older adults. The scale demonstrated good internal consistency (Cronbach’s α = .859).

Purpose in Life Scale is part of Ryff's Scales of Psychological Well-Being (SPWB), originally developed by Ryff [9] to assess eudaimonic psychological well-being. The subscale evaluates the extent to which individuals perceive their lives as meaningful, have goals and a sense of direction, and hold beliefs that give purpose to their lives. The total score is calculated by summing the responses for all items, with higher scores indicating a stronger sense of purpose in life. The Spanish adaptation of Ryff's Psychological Well-Being Scales was conducted by Díaz et al. [10].

EURO-D scale was originally developed by Prince et al. [11] as a harmonized measure of depressive symptoms in older adults, enabling comparisons across European populations. It comprises 12 items covering different dimensions of depressive symptomatology, including depressed mood, pessimism, feelings of guilt, sleep disturbances, loss of interest, irritability, appetite changes, fatigue, concentration difficulties, lack of enjoyment, tearfulness, and thoughts of death. Each item is scored dichotomously (0 = symptom absent; 1 = symptom present), yielding a total score ranging from 0 to 12, with higher scores indicating greater depressive symptomatology. The Spanish version was validated by Larraga et al. [12]. The Spanish version demonstrated acceptable internal consistency (Cronbach’s α = .75 and .79 across the two study phases) and test–retest reliability. The authors also reported good criterion validity for detecting probable cases of depression, supporting its use in older Spanish populations. A score of 4 or more indicates probable depression [11].

Goldsmiths Musical Sophistication Index (Gold-MSI) is a self-report instrument developed by Müllensiefen et al. [13] to assess musical skills and behaviours in the general population. Its musical training subscale was used to describe participants' musical background at baseline.

**Neuropsychological evaluation**

Mini-Mental State Examination (MMSE) is a brief standardized cognitive screening instrument developed by Folstein et al. [14] to assess cognitive functioning and identify cognitive impairment. The instrument consists of 30 items, yielding a maximum score of 30 points, and evaluates several cognitive domains, including temporal and spatial orientation, immediate registration, attention and calculation, delayed recall, language, and visuoconstructive abilities. Higher scores indicate better cognitive functioning, with lower scores suggesting greater cognitive impairment. The Spanish adaptation of the MMSE by Blesa et al. [15] demonstrated excellent internal consistency (Cronbach's α = .94), test–retest reliability (ICC = .87), and inter-rater reliability (ICC = .96).

Cambridge Neuropsychological Test Automated Battery (CANTAB) is a computerized neuropsychological assessment battery designed to evaluate a range of cognitive functions, including memory, attention, processing speed, and executive functioning. Its non-verbal tasks are administered through a touch-screen interface, allowing the standardized assessment of cognitive performance while minimizing the influence of verbal and language demands [16]. In the present study, three CANTAB tasks were administered: the Motor Screening Task (MOT), which assesses sensorimotor coordination and the ability to follow task instructions; the Spatial Working Memory task (SWM), which evaluates visuospatial working memory and strategic search; and the Multitasking Test (MTT), which assesses multitasking ability, cognitive flexibility, and the capacity to manage conflicting information and interference.

*Motor Screening Task* (MOT) assesses participants’ basic sensorimotor abilities and familiarity with the CANTAB touch-screen interface. Participants are required to select a series of crosses appearing at different locations on the screen as quickly and accurately as possible. The MOT was used to check that participants could use the touch screen and follow the instructions, and was not analyzed as an outcome.

*Spatial Working Memory* (SWM) assesses visuospatial working memory and strategic search abilities. Participants are required to find hidden tokens by searching a series of boxes on the screen, while avoiding revisiting boxes in which tokens have already been found or that have previously been identified as empty. The task involves increasing levels of difficulty, with four-, six-, eight- and twelve-token trials.

*Multitasking Test* (MTT) assesses executive functioning, particularly cognitive flexibility, task switching, and the ability to manage conflicting information. Participants are required to respond to arrows presented on either side of the screen, following instructions based either on the arrow’s direction or its location. The task includes blocks in which a single rule is applied and blocks in which participants must alternate between the two rules. Congruent and incongruent trials also assess the ability to resolve interference from conflicting information.

Phonemic verbal fluency assesses verbal retrieval and executive functions, particularly strategic search, cognitive flexibility, and response inhibition. Participants are instructed to generate as many words as possible beginning with a specified letter within 60 seconds, avoiding proper nouns and repetitions. The score was the total number of correct words for the three letters. Higher scores indicate better performance [17].

Semantic verbal fluency assesses lexical retrieval and semantic memory. Participants are asked to generate as many words as possible belonging to a given semantic category within 60 seconds. In the present study, only the animal category was used, and performance was measured by the total number of correct, non-repeated responses. Higher scores indicate better performance.

**Procedure**

All questionnaire-based measures were developed and administered using the Qualtrics platform. The assessment protocol was organized into two sections. The first consisted of a sociodemographic questionnaire, completed by caregivers based on the information available to them and, whenever possible, in collaboration with the participants. The second comprised the psychological questionnaires and cognitive screening measures, which were administered to participants by a trained neuropsychologist. At the beginning of each interview, a brief conversation was held with both the participant and their caregiver to assess the participant's level of alertness, general awareness, and ability to understand and respond to the subjective assessment questions. This initial interaction helped determine whether participants were able to provide reliable self-reported information. The computerized CANTAB tasks were administered during a separate assessment session to minimize cumulative fatigue, particularly given the older age of the study population.

The complete assessment protocol, including the sociodemographic, psychological and neuropsychological measures and saliva samples, was administered at baseline (pre-intervention; TP1) and following the intervention (post-intervention; TP4), after instrumental performance.

In addition, the computerized CANTAB tasks, verbal fluency assessment and saliva samples were collected at four time points (TPs) throughout the longitudinal study, except verbal fluency, which was first assessed at TP2. In addition to the baseline and post-intervention assessments, additional measures were collected following the first intervention phase (music listening; TP2) and the second intervention phase (singing; TP3), as illustrated in Figure 1. The neuropsychological assessments at the four time points are referred to as M0 to M3; they took place in approximately the same weeks as saliva collection. At M3, 9 of the 15 MIG participants completed the questionnaires, and only 2 of the 8 non-MIG participants did; most non-MIG participants did not complete them because of poor health or lack of cooperation. CANTAB and verbal fluency data were available for at least 13 of the 15 MIG participants and 7 of the 8 non-MIG participants at each time point.

**References**

[1] N.A. Pachana, G.J. Byrne, H. Siddle, N. Koloski, E. Harley, E. Arnold, Development and validation of the Geriatric Anxiety Inventory, Int Psychogeriatr 19(1) (2007) 103-14.

[2] M. Márquez-González, A. Losada, V. Fernández-Fernández, N.A. Pachana, Psychometric properties of the Spanish version of the Geriatric Anxiety Inventory, Int Psychogeriatr 24(1) (2012) 137-44.

[3] J. Lubben, E. Blozik, G. Gillmann, S. Iliffe, W. von Renteln Kruse, J.C. Beck, A.E. Stuck, Performance of an abbreviated version of the Lubben Social Network Scale among three European community-dwelling older adult populations, Gerontologist 46(4) (2006) 503-13.

[4] J. de Jong-Gierveld, F. Kamphuis, The development of a Rasch-type loneliness scale, Appl Psychol Meas 9(3) (1985) 289-299.

[5] J. Buz, D. Perez-Arechaederra, Psychometric properties and measurement invariance of the Spanish version of the 11-item De Jong Gierveld loneliness scale, Int Psychogeriatr 26(9) (2014) 1553-1564.

[6] M. Hyde, R.D. Wiggins, P. Higgs, D.B. Blane, A measure of quality of life in early old age: the theory, development and properties of a needs satisfaction model (CASP-19), Aging Ment Health 7(3) (2003) 186-94.

[7] A. Börsch-Supan, M. Brandt, C. Hunkler, T. Kneip, J. Korbmacher, F. Malter, B. Schaan, S. Stuck, S. Zuber, S.C.C. Team, Data resource profile: the survey of health, ageing and retirement in Europe (SHARE), Int J Epidemiol 42(4) (2013) 992-1001.

[8] G. Pérez-Rojo, N. Martín, C. Noriega, J. López, Psychometric properties of the CASP-12 in a Spanish older community dwelling sample, Aging Ment Health 22(5) (2018) 700-708.

[9] C.D. Ryff, Happiness is everything, or is it? Explorations on the meaning of psychological well-being, J Pers Soc Psychol 57(6) (1989) 1069-1081.

[10] D. Díaz, R. Rodríguez-Carvajal, A. Blanco, B. Moreno-Jiménez, I. Gallardo, C. Valle, D. van Dierendonck, Adaptación española de las escalas de bienestar psicológico de Ryff, Psicothema 18(3) (2006) 572-577.

[11] M.J. Prince, F. Reischies, A.T. Beekman, R. Fuhrer, C. Jonker, S.L. Kivela, B.A. Lawlor, A. Lobo, H. Magnusson, M. Fichter, H. van Oyen, M. Roelands, I. Skoog, C. Turrina, J.R. Copeland, Development of the EURO-D scale--a European, Union initiative to compare symptoms of depression in 14 European centres, Br J Psychiatry 174 (1999) 330-8.

[12] L. Larraga, P. Saz, M.E. Dewey, G. Marcos, A. Lobo, Z. Workgroup, Validation of the Spanish version of the EURO-D scale: an instrument for detecting depression in older people, Int J Geriatr Psychiatry 21(12) (2006) 1199-205.

[13] D. Müllensiefen, B. Gingras, J. Musil, L. Stewart, The musicality of non-musicians: an index for assessing musical sophistication in the general population, PLoS One 9(2) (2014) e89642.

[14] M.F. Folstein, S.E. Folstein, P.R. McHugh, "Mini-mental state". A practical method for grading the cognitive state of patients for the clinician, J Psychiatr Res 12(3) (1975) 189-98.

[15] R. Blesa, M. Pujol, M. Aguilar, P. Santacruz, I. Bertran-Serra, G. Hernandez, J.M. Sol, J. Pena-Casanova, N.G.N.o. Cognitive, D. Functional Instruments for, Clinical validity of the 'mini-mental state' for Spanish speaking communities, Neuropsychologia 39(11) (2001) 1150-7.

[16] T.W. Robbins, M. James, A.M. Owen, B.J. Sahakian, L. McInnes, P. Rabbitt, Cambridge Neuropsychological Test Automated Battery (CANTAB): a factor analytic study of a large sample of normal elderly volunteers, Dementia 5(5) (1994) 266-81.

[17] M. Casals-Coll, G. Sánchez-Benavides, M. Quintana, R. Manero, T. Rognoni, L. Calvo, R. Palomo, F. Aranciva, F. Tmayo, J. Peña-Casanova, Spanish normative studies in young adults (NEURONORMA young adults project): norms for verbal fluency tests, Neurologia 28 (2013) 33-40.
